# Narrative Documentation, the Age-Friendly 4Ms, and Potentially Avoidable Nursing Home Hospital Transfers

**DOI:** 10.64898/2026.12.02.26369525

**Authors:** Philip Amewudah, Mihail Popescu, Kimberly R. Powell

## Abstract

**Background and Objectives:** Many nursing home-to-hospital transfers are judged potentially avoidable, yet the structured items of a review tool may miss how a change in condition unfolded and what residents wanted. Guided by the Age-Friendly 4Ms, we examined whether narrative documentation identifies potentially avoidable transfers beyond those structured items, and for whom.

**Research Design and Methods:** Secondary analysis of 3,673 transfers (median age 76 years; 25% involving Black residents; 98% long-stay) of 1,721 residents in 16 Missouri nursing homes, 2016–2020, reviewed with an adapted INTERACT tool. Penalized logistic regression with facility and resident random effects was validated on unseen residents and facilities, with a within-facility shuffling control. 4M representations and a 4M-structured transformer were explored.

**Results:** Half of transfers (50.4%) were judged potentially avoidable. Structured items gave an area under the ROC curve of 0.625, and the transformer did not improve on it (0.627). Adding hindsight-masked notes raised it to 0.660 (p = .010); the gain vanished when notes were shuffled within facility. Gains were largest for residents with dementia or aged 85 or older. Falls, telephone-only evaluation, and documented preferences to treat in place marked avoidable transfers; on-site management and APRN evaluation marked unavoidable ones. Semantic 4M representations, but not mention counts, improved on structured items.

**Discussion and Implications:** Transfer narratives record how a change in condition was handled and what residents wanted, which structured items capture poorly. Discrimination suits prioritizing quality-improvement review, not bedside decisions. In-person clinician evaluation and documented goals of care are improvement targets.

## Background and Objectives

Hospital transfers of nursing home residents are common, and many may not be necessary. When physicians and nurses reviewed 200 hospitalizations of Georgia nursing home residents, they rated 67% potentially avoidable (Ouslander et al., 2010), and about three fifths of the hospitalizations of long-stay residents nationally were for conditions classed as potentially avoidable (Spector et al., 2013). Transfers expose residents to the risks of emergency care and the disruption of moving between settings, risks that fall heavily on residents living with dementia (Powell et al., 2023), and potentially avoidable hospitalizations of dually eligible residents cost Medicare and Medicaid an estimated $2.6 billion in 2005 (Walsh et al., 2010). The Missouri Quality Initiative (MOQI), part of a national initiative to reduce such hospitalizations, placed advanced practice registered nurses (APRNs) in nursing homes and supported staff in using the INTERACT quality improvement tools (Popejoy et al., 2019; Rantz et al., 2017; Vogelsmeier et al., 2021).

Whether a transfer was avoidable is usually decided after the fact, through root cause review (Ouslander et al., 2016; Popejoy et al., 2019), and the judgment depends on who makes it. Frontline staff in one study rated 76% of transfers not avoidable (Lamb et al., 2011), whereas MOQI APRNs, working through structured team review, judged 54% potentially avoidable (Popejoy et al., 2019). The determination is harder still at the time of transfer, when clinicians face incomplete information, family preferences, and limited on-site resources (Unroe et al., 2018). If information documented around the transfer could indicate which transfers are likely to be judged avoidable, it could direct review effort and, in time, support decisions at the bedside.

We framed the problem with the Age-Friendly Health Systems 4Ms, What Matters, Medication, Mentation, and Mobility (Institute for Healthcare Improvement, 2020; Mate et al., 2018). Root cause reviews attribute avoidable transfers to three groups of reasons: a change in condition that could have been recognized or treated earlier; care processes and on-site resources that determined whether the resident could be managed in place; and the goals and preferences of the resident and family (Ouslander et al., 2016; Popejoy et al., 2019; Unroe et al., 2018). The 4Ms run through all three. Falls and acute changes in mentation are common triggers, medication events are a frequent focus of review, and What Matters captures the goals of care that decide whether treatment in place is appropriate. Much of this information is written in narrative rather than checked on a form, particularly how a change looked against the resident’s usual state, a distinction that matters most for residents living with dementia.

Powell et al. (2026) applied natural language processing to MOQI care-team messages and found associations between 4M content and avoidable transfers among residents living with dementia. Whether narrative documentation adds information about avoidability beyond the structured items of a review tool, once residents and facilities are accounted for and findings are tested in residents and nursing homes not used to build the model, has not been established, nor whether such a signal reflects the specific event rather than a facility’s documentation style. In this proof-of-concept study, we asked whether narrative notes add information beyond structured items, whether that information is specific to the event, and which documented factors distinguish potentially avoidable from unavoidable transfers. We expected that the narratives would add event-specific information and that the gain would be largest for residents living with dementia. We also examined how 4M information is best represented, whether a transformer organized around the 4Ms improves on regression, and whether linked care-team messages add information.

## Research Design and Methods

### Design, setting, and sample

We conducted a retrospective secondary analysis of transfer review records from MOQI, a Centers for Medicare & Medicaid Services demonstration project in 16 nursing homes in and around a large Midwestern city, each with a full-time APRN (Popejoy et al., 2019; Rantz et al., 2017). For every hospital transfer of an enrolled resident from October 1, 2016, to September 30, 2020, the APRN completed a slightly adapted INTERACT Quality Improvement Tool for Review of Acute Care Transfers, version 3.0, from chart review and staff interviews; Powell et al. (2026) analyzed the same records. The analytic sample comprised 3,673 transfers with a recorded avoidability determination among 1,721 residents; 739 residents had two or more transfers, and 8 moved between facilities (Supplementary Table S1). The University of Missouri Institutional Review Board approved the study under the same protocol as Powell et al. (2026), #2009109. We followed the TRIPOD+AI reporting guideline (Collins et al., 2024).

### Outcome

The outcome was the review team’s yes-or-no answer to the question “Was the transfer potentially preventable (avoidable)?“; following Popejoy et al. (2019), we use the term avoidable. Each month the APRN, the project coordinator, and the APRN supervisor reviewed all completed tools and agreed on the determination, using the Five Whys root cause technique (Popejoy et al., 2019).

### Predictors, notes, and messages

Predictors were limited to information about the resident and the events before the transfer, from the first three sections of the tool. Sections describing the transfer, its outcome, or improvement opportunities were never used, nor items that explain the transfer rather than describe the situation before it (Supplementary Methods). The 78 structured columns came from 70 predefined features (Supplementary Table S2) covering demographics, comorbidities, cognitive and functional status, prior hospital use, nursing assistant observations, falls and skin changes, vital signs, acute symptoms, laboratory findings, medications, advance care planning, provider evaluation and INTERACT tool use, and checklist items describing the 4Ms. Race and ethnicity were recorded as one item with seven categories, and categories below 2% of transfers were pooled as other; the tool did not record sex or gender. Narrative notes came from the tool’s 14 free-text items (Supplementary Table S3); the description of the change that led to the transfer was completed for 95.2% of transfers and the description of how it was evaluated and managed for 89.3%. Because the notes were written during review, we removed text that explicitly stated a transfer had occurred (a hindsight mask) and used unmasked notes only in a sensitivity analysis. Care-team messages from a secure messaging platform (Powell et al., 2023, 2026) were linked to a transfer if sent within a window ending the day before the transfer day: 221 transfers (6.0%) had a message within the primary 7-day window, and 290, 384, and 487 within 14, 30, and 60 days.

### Text representations and models

The notes were represented in two ways: embeddings of the note fields and messages from a frozen clinical language model (BioClinical-ModernBERT; Sounack et al., 2025), and a combined view of word-frequency features, embeddings, and similarity to seven care-process descriptions of the full masked narrative and, separately, the messages. Both representations also included counts of 4M mentions from a 4M named entity recognizer developed in earlier work. 4M content was also represented either as counts of mentions mapped to an expert taxonomy of 396 4M concepts (Farmer et al., 2025) or as semantic similarity to two sets of 34 reference descriptions: branches of the taxonomy, and clinically framed 4M situations such as a fall without injury with stable vital signs (Supplementary Methods). The main models were ridge-penalized logistic regression models with random intercepts for facility and resident. The reference model used structured predictors only, and each text model added one representation. We also fitted gradient-boosted trees (XGBoost; Chen & Guestrin, 2016) with the same random effects and a transformer that organizes structured fields, notes, 4M concepts, and messages by the 4Ms and uses the taxonomy to guide attention. All preprocessing and tuning were done within the training data of each fold.

### Validation and analysis

In the primary validation scheme, test folds contained residents and facilities not seen in training (5 folds, repeated 3 times; 3,616 transfers, excluding the 57 transfers of residents who moved between facilities). Secondary schemes held out whole facilities, held out residents within known facilities, or trained on the earlier 70% of transfers and tested on the latest 30% (1,102 transfers). We report the area under the receiver operating characteristic curve (AUROC), calibration, and net benefit (Vickers & Elkin, 2006), with confidence intervals and paired differences from a two-stage cluster bootstrap with 1,000 replicates, resampling facilities and then residents. All p values are nominal and are not adjusted for multiple comparisons; we interpret each comparison on its own and make no claim of overall significance.

Two controls tested whether the text gain was genuine. Text was shuffled among transfers in the same facility, which keeps each facility’s documentation style but breaks the link between a note and its transfer, and models were refitted with unmasked notes. The added value of messages was tested with a joint Wald test among transfers with linked messages. For interpretation, we report odds ratios from the penalized models, which are shrunk toward 1 and indicate direction and relative strength, with their agreement in sign across training folds: for structured predictors from the structured-only model, and for the narrative from a model adding similarity to the 34 clinically framed signals. Odds ratios were not computed for word-frequency or embedding components, which have no clinical meaning and whose orientation differs across folds; their contribution was judged by discrimination and the two controls. We summarize performance by dementia status, age group, and race. Missing data, sensitivity analyses, and software are described in the Supplementary Methods.

### Use of generative AI

A generative AI tool was used in the preparation of this work. Claude was used for proofreading and editing of text and language polishing, for code generation and optimization, and for literature search and summarization. All AI-assisted output was reviewed, verified, and edited by the authors, who take full responsibility for the content of the manuscript. The AI tool is not listed as an author.

## Results

### Sample characteristics

Care teams judged 1,851 of the 3,673 transfers (50.4%) potentially avoidable (Table 1). The median age at transfer was 76 years, 25.2% of transfers were of Black residents, and 43.3% involved a do-not-resuscitate order. The largest differences between the groups concerned what prompted the transfer and how it was handled. A fall was reported before 19.1% of avoidable transfers and 7.3% of the others, and telephone was the highest level of provider evaluation for 63.6% and 48.7%, whereas APRN examination or consultation (28.9% vs 39.1%) and an in-person physician visit (5.5% vs 9.9%) were less common among avoidable transfers. Facilities differed widely, with avoidable shares from 13.9% to 66.7% (Supplementary Table S4). Missing values, chiefly vital signs, were largely explained by facility and other recorded items, and alternative handling of them changed discrimination by 0.003 or less (Supplementary Table S5).

**Table 1.** Characteristics of Transfers by Avoidability Determination.

| **Characteristic** | **All (n = 3,673)** | **Potentially avoidable (n = 1,851)** | **Not avoidable (n = 1,822)** | **SMD** | **Missing, %** |
|---|---|---|---|---|---|
| *Resident* |  |  |  |  |  |
| Age, years, median [IQR] | 76 [66, 86] | 78 [67, 87] | 74 [65, 84] | 0.21 | 0.1 |
| Race: Black or African American, n (%) | 924 (25.2) | 496 (26.8) | 428 (23.5) | 0.08 | 0 |
| Race: White, n (%) | 2,664 (72.5) | 1,310 (70.8) | 1,354 (74.3) | −0.08 | 0 |
| Race: other, n (%) | 85 (2.3) | 45 (2.4) | 40 (2.2) | 0.02 | 0 |
| Long-stay admission, n (%) | 3,609 (98.3) | 1,823 (98.5) | 1,786 (98.0) | 0.04 | 0 |
| Days since admission, median [IQR] | 190 [48, 568] | 206 [51, 600] | 181 [45, 539] | −0.01 | 1.3 |
| Dementia stage (0 none to 4 final), median [IQR] | 0 [0, 2] | 0 [0, 2] | 0 [0, 2] | 0.17 | 8.4 |
| Congestive heart failure, n (%) | 1,241 (33.8) | 620 (33.5) | 621 (34.1) | −0.01 | 0 |
| Diabetes, n (%) | 1,639 (44.6) | 804 (43.4) | 835 (45.8) | −0.05 | 0 |
| Hemodialysis, n (%) | 306 (8.3) | 115 (6.2) | 191 (10.5) | −0.15 | 0 |
| Do not resuscitate, n (%) | 1,590 (43.3) | 819 (44.2) | 771 (42.3) | 0.04 | 0 |
| *Acute change before transfer* |  |  |  |  |  |
| Fall reported, n (%) | 487 (13.3) | 354 (19.1) | 133 (7.3) | 0.35 | 0 |
| Fall without trauma, n (%) | 404 (11.0) | 288 (15.6) | 116 (6.4) | 0.30 | 0 |
| Trauma, n (%) | 105 (2.9) | 82 (4.4) | 23 (1.3) | 0.19 | 0 |
| Altered mental status, n (%) | 923 (25.1) | 494 (26.7) | 429 (23.5) | 0.07 | 0 |
| Behavioral symptoms, n (%) | 203 (5.5) | 84 (4.5) | 119 (6.5) | −0.09 | 0 |
| Heart rate, beats/min, median [IQR] | 84 [72, 98] | 82 [72, 97] | 85 [74, 100] | −0.14 | 35.1 |
| Respiratory rate, breaths/min, median [IQR] | 20 [18, 22] | 20 [18, 22] | 20 [18, 22] | −0.13 | 38.7 |
| Oxygen saturation, %, median [IQR] | 94 [91, 96] | 94 [91, 96] | 94 [90, 96] | 0.01 | 47.1 |
| *Evaluation and management before transfer* |  |  |  |  |  |
| Highest-level provider evaluation: none | 588 (16.0) | 234 (12.6) | 354 (19.4) | −0.19 | 0 |
| Highest-level provider evaluation: telephone | 2,065 (56.2) | 1,178 (63.6) | 887 (48.7) | 0.30 | 0 |
| Highest-level provider evaluation: secure text | 154 (4.2) | 71 (3.8) | 83 (4.6) | −0.04 | 0 |
| Highest-level provider evaluation: NP, PA, or APRN visit | 585 (15.9) | 267 (14.4) | 318 (17.5) | −0.08 | 0 |
| Highest-level provider evaluation: physician visit | 281 (7.7) | 101 (5.5) | 180 (9.9) | −0.17 | 0 |
| APRN examined or consulted, n (%) | 1,248 (34.0) | 535 (28.9) | 713 (39.1) | −0.22 | 0 |
| INTERACT tool used (Stop and Watch, SBAR, or Care Path), n (%) | 1,823 (49.6) | 925 (50.0) | 898 (49.3) | 0.01 | 0 |
| Advance care planning considered, n (%) | 2,114 (57.6) | 1,027 (55.5) | 1,087 (59.7) | −0.08 | 0 |
| *Text* |  |  |  |  |  |
| Any narrative note, n (%) | 3,670 (99.9) | 1,848 (99.8) | 1,822 (100.0) | −0.06 | 0 |
| Linked care-team messages, 7 days, n (%) | 221 (6.0) | 80 (4.3) | 141 (7.7) | −0.14 | 0 |
| Affirmed Mobility mentions in notes, mean (% any) | 1.37 (48.8) | 1.57 (54.0) | 1.17 (43.4) | 0.18 | 0 |
| Affirmed What Matters mentions in notes, mean (% any) | 2.52 (74.9) | 2.70 (77.1) | 2.33 (72.7) | 0.14 | 0 |

*Note.* APRN = advanced practice registered nurse; IQR = interquartile range; NP = nurse practitioner; PA = physician assistant; SBAR = Situation-Background-Assessment-Recommendation; SMD = standardized mean difference (avoidable minus not avoidable). Values are per transfer, before imputation; percentages use non-missing values. Rows are a selection; all features are in Supplementary Table S2, and facility-level characteristics are in Supplementary Table S4.

### Identifying potentially avoidable transfers

In the primary scheme, structured predictors alone gave an AUROC of 0.625 (95% CI 0.591–0.661; Table 2). Narrative embeddings with 4M counts raised it to 0.649 (difference 0.024, 95% CI 0.003–0.044, p = .024), and lexical and embedding views of the full narrative to 0.660 (difference 0.035, 95% CI 0.008–0.060, p = .010; Figure 1A); gradient-boosted trees gave similar results (0.619 without text and 0.647 with it). The transformer did not improve on structured predictors (0.627; difference 0.002, 95% CI −0.026 to 0.036, p = .87). The ordering held in the other schemes, with wider intervals (Supplementary Figure S1): 0.619 against 0.645 with whole facilities held out (p = .08), 0.686 against 0.714 with residents held out within known facilities (p = .008), and 0.617 against 0.644 in the latest 30% of transfers (p = .12). The best text model was also better calibrated (slope 0.95 vs 0.85; Brier score 0.230 vs 0.241). Its net benefit exceeded that of flagging every transfer from a threshold of 0.3 upward; at 0.4 it was 0.203, against 0.190 for structured predictors and 0.169 for flagging every transfer (Supplementary Figure S2).

**Figure 1.**
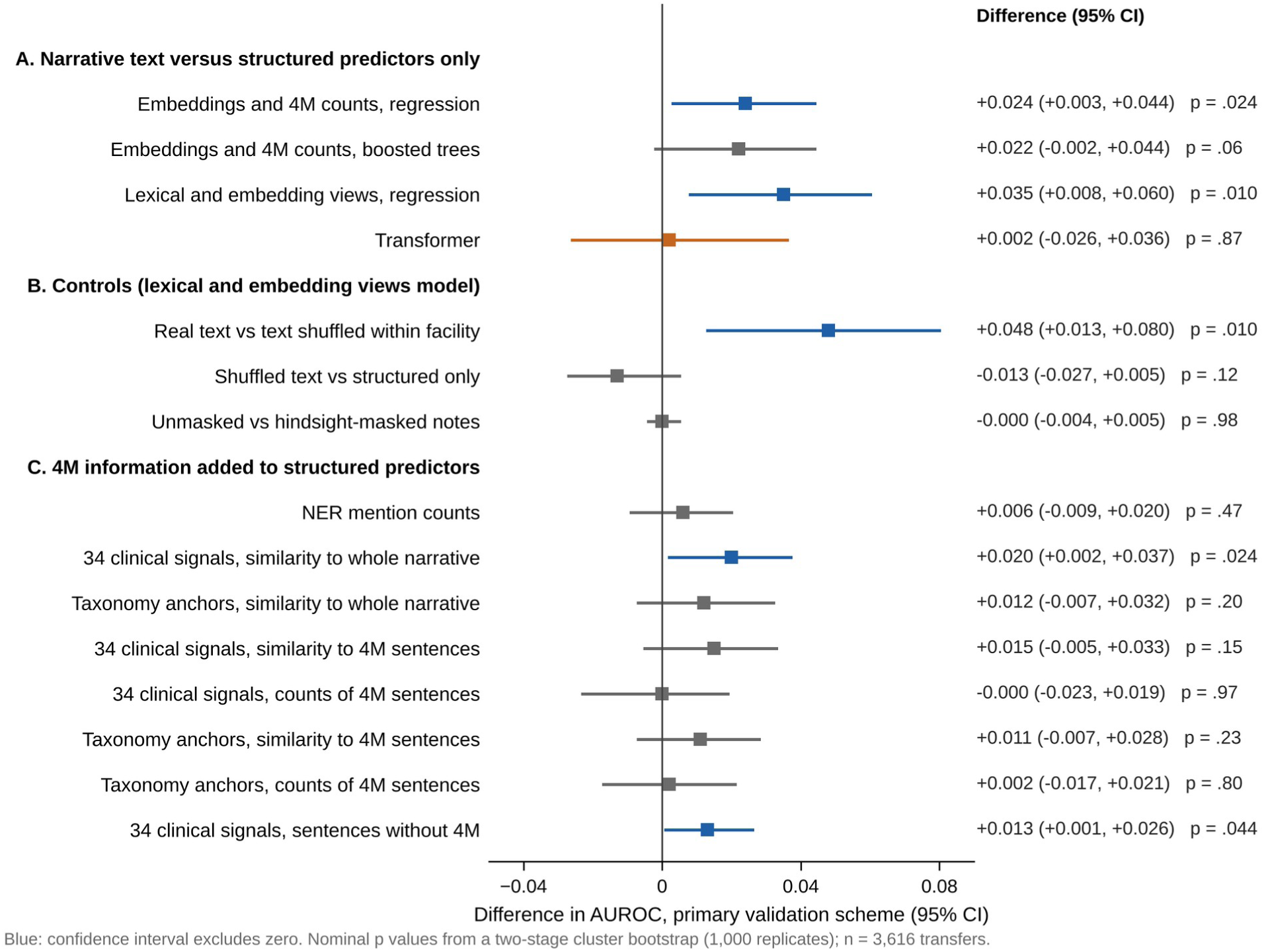
Paired differences in AUROC in the primary validation scheme (n = 3,616). (A) Text models and the transformer compared with structured predictors alone (transformer in orange). (B) Controls for the model with lexical and embedding views: real against shuffled text, shuffled text against structured predictors alone, and unmasked against hindsight-masked notes. (C) Blocks of 4M information added to structured predictors, including both anchor sets as counts and as similarities. Squares show the difference and lines its 95% confidence interval; blue marks other intervals that exclude zero. P values are nominal. AUROC = area under the receiver operating characteristic curve; NER = named entity recognizer.

**Table 2.** Discrimination and Calibration of the Prediction Models.

| **A. AUROC (95% CI) by validation scheme** |  |  |  |  |  |
| **Model** | **Primary: residents and facilities held out (n = 3,616)** | **Facilities held out (n = 3,673)** | **Residents held out (n = 3,673)** | **Temporal: latest 30% (n = 1,102)** |  |
|---|---|---|---|---|---|
| Structured predictors, regression | 0.625 (0.591–0.661) | 0.619 (0.585–0.658) | 0.686 (0.652–0.717) | 0.617 (0.552–0.691) |  |
| Structured predictors, gradient-boosted trees | 0.619 (0.583–0.658) | 0.605 (0.567–0.645) | 0.689 (0.652–0.722) | 0.626 (0.568–0.696) |  |
| Structured + narrative embeddings and 4M counts, regression | 0.649 (0.609–0.684) | 0.636 (0.596–0.674) | 0.699 (0.658–0.733) | 0.630 (0.577–0.690) |  |
| Structured + narrative embeddings and 4M counts, gradient-boosted trees | 0.647 (0.608–0.683) | 0.634 (0.594–0.676) | 0.711 (0.671–0.742) | 0.655 (0.603–0.713) |  |
| Structured + lexical and embedding views of the narrative, regression | 0.660 (0.621–0.700) | 0.645 (0.606–0.686) | 0.714 (0.671–0.748) | 0.644 (0.577–0.721) |  |
| Transformer | 0.627 (0.592–0.665) | 0.635 (0.596–0.677) | 0.683 (0.641–0.717) | 0.636 (0.591–0.678) |  |
| Transformer on the regression residual | 0.582 (0.528–0.650) | 0.607 (0.556–0.669) | 0.669 (0.639–0.698) | 0.580 (0.523–0.644) |  |
| **B. Accuracy and calibration in the primary scheme (n = 3,616)** |  |  |  |  |  |
| **Model** | **AUPRC** | **Brier score** | **Calibration slope** | **Calibration intercept** | **Pooled facility AUROC (I<sup>2</sup>)** |
| Structured predictors, regression | 0.601 | 0.241 | 0.85 | 0.16 | 0.642 (59%) |
| Structured predictors, gradient-boosted trees | 0.600 | 0.240 | 0.96 | 0.00 | 0.634 (67%) |
| Structured + narrative embeddings and 4M counts, regression | 0.628 | 0.234 | 0.86 | 0.16 | 0.660 (68%) |
| Structured + narrative embeddings and 4M counts, gradient-boosted trees | 0.629 | 0.232 | 1.11 | −0.02 | 0.661 (70%) |
| Structured + lexical and embedding views of the narrative, regression | 0.633 | 0.230 | 0.95 | 0.15 | 0.667 (72%) |
| Transformer | 0.593 | 0.237 | 0.79 | −0.12 | 0.652 (51%) |
| Transformer on the regression residual | 0.586 | 0.251 | 0.58 | −0.28 | 0.644 (58%) |

*Note.* Values in Panel A are AUROC (95% confidence interval from a two-stage cluster bootstrap resampling facilities, then residents). Predictions are averaged over repeats (3 repeats of 5 folds in the primary and resident schemes, 2 in the facility scheme, a single split in the temporal scheme). The 57 transfers of residents who moved between facilities cannot be placed in the primary scheme. Regression models are penalized logistic models with facility and resident random intercepts; gradient-boosted trees and the transformer include the same random effects. AUPRC = area under the precision-recall curve; AUROC = area under the receiver operating characteristic curve.

### Is the narrative signal specific to the transfer?

Shuffling the text among transfers in the same facility removed the gain (Figure 1B). With shuffled text the best text model reached 0.612, no better than structured predictors (difference −0.013, p = .12), and real text beat shuffled text by 0.048 (95% CI 0.013–0.080, p = .010); the narrative embedding model behaved the same way (real minus shuffled 0.041, p = .004). Unmasked notes gave the same AUROC as masked notes (differences 0.000, p ≥ .84).

### What distinguished potentially avoidable transfers

A reported fall had the strongest association with a potentially avoidable transfer (odds ratio [OR] 1.89; Table 3A), and trauma (1.74), reduced intake or dehydration symptoms noted by nursing assistants (1.49), as-needed respiratory medication (1.37), and telephone as the highest level of provider evaluation (1.36) leaned the same way, as did older age and more advanced dementia. Consideration of advance care planning (0.72), hemodialysis (0.73), APRN examination or consultation (0.74), and use of an INTERACT tool (0.80) pointed the other way. All but one predictor kept its direction in every training fold, and the ranking agreed closely with SHAP importance from gradient-boosted trees (Spearman ρ = 0.84). In the narrative (Table 3B), notes resembling a fall, family conflict over the care plan, a preference to treat in place, unclear care preferences, severe agitation, or an explicit request to avoid transfer were associated with higher odds of a potentially avoidable transfer (ORs per SD 1.03 to 1.15). Notes resembling on-site wound care, a delirium trigger treated on site, restorative nursing, bedside radiography, refusal of aggressive interventions, or deprescribing were associated with lower odds (0.80 to 0.95). These associations describe how the documentation of the two kinds of transfer differs; they are not estimates of cause.

**Table 3.** Structured Predictors and Narrative 4M Signals Associated With a Potentially Avoidable Transfer.

| **A. Structured predictors (20 largest standardized odds ratios)** |  |  |  |  |  |  |
| **Predictor** | **Domain** | **OR** | **OR per SD** | **Range across folds (OR per SD)** | **Same direction in folds, %** | **Mean SHAP (boosted trees)** |
|---|---|---|---|---|---|---|
| Fall reported before transfer | Falls, weight, and skin | 1.89 | 1.24 | 1.10–1.20 | 100 | 0.174 |
| Advance care planning considered | 4M: What Matters | 0.72 | 0.85 | 0.87–0.97 | 100 | 0.048 |
| Highest provider evaluation: telephone | Evaluation before transfer | 1.36 | 1.16 | 1.10–1.19 | 100 | 0.239 |
| APRN examined or consulted | Evaluation before transfer | 0.74 | 0.87 | 0.86–0.93 | 100 | 0.097 |
| Oxygen flow at transfer | Vital signs | 0.88 | 0.88 | 0.86–0.95 | 100 | 0.024 |
| SBAR used | Evaluation before transfer | 1.26 | 1.12 | 1.02–1.07 | 100 | 0.012 |
| Respiratory rate at transfer | Vital signs | 0.89 | 0.89 | 0.89–0.95 | 100 | 0.072 |
| Dementia stage | Cognitive and functional status | 1.12 | 1.12 | 1.09–1.12 | 100 | 0.050 |
| Reduced intake or dehydration symptoms | Nursing assistant observations | 1.49 | 1.12 | 1.02–1.06 | 100 | 0.037 |
| INTERACT tool used | Evaluation before transfer | 0.80 | 0.90 | 0.93–0.99 | 100 | 0.011 |
| Trauma | 4M: Mobility | 1.74 | 1.10 | 1.02–1.06 | 100 | 0.023 |
| Highest provider evaluation: none | Evaluation before transfer | 0.78 | 0.91 | 0.92–0.97 | 100 | 0.239 |
| Comorbidity index | Comorbidities | 0.91 | 0.91 | 0.91–1.01 | 80 | 0.031 |
| Hemodialysis | Comorbidities | 0.73 | 0.92 | 0.95–0.98 | 100 | 0.041 |
| Altered mental status | 4M: Mentation | 1.22 | 1.09 | 1.03–1.09 | 100 | 0.066 |
| Temperature not recorded | Vital signs | 0.84 | 0.92 | 0.90–0.95 | 100 | 0.114 |
| Fall without trauma | Acute symptoms | 1.31 | 1.09 | 1.06–1.11 | 100 | 0.032 |
| Age | Demographics | 1.09 | 1.09 | 1.07–1.13 | 100 | 0.110 |
| As-needed respiratory medication given | Medications and treatments | 1.37 | 1.09 | 1.02–1.06 | 100 | 0.022 |
| Congestive heart failure | Comorbidities | 1.19 | 1.08 | 1.02–1.09 | 100 | 0.027 |
| **B. Clinically framed 4M signals in the narrative (signals with the same direction in every fold)** |  |  |  |  |  |  |
| **Signal (similarity of the notes to)** | **M** | **OR per SD** | **Range across folds** | **Same direction in folds, %** |  |  |
| *Higher odds of a potentially avoidable transfer* |  |  |  |  |  |  |
| Acute fall with suspected physical trauma or fracture | Mobility | 1.15 | 1.10–1.19 | 100 |  |  |
| Psychiatric or behavioral health consult on site | Mentation | 1.15 | 1.04–1.21 | 100 |  |  |
| Surrogate or family conflict over the care plan | What Matters | 1.15 | 1.09–1.19 | 100 |  |  |
| Preference to treat in place | What Matters | 1.15 | 1.10–1.19 | 100 |  |  |
| Physical or occupational therapy evaluation on site | Mobility | 1.10 | 1.02–1.17 | 100 |  |  |
| Severe acute agitation, combativeness, or behavioral crisis | Mentation | 1.08 | 1.04–1.17 | 100 |  |  |
| Fall without injury, vital signs stable | Mobility | 1.07 | 1.01–1.08 | 100 |  |  |
| Unclear or missing care preferences | What Matters | 1.06 | 1.01–1.13 | 100 |  |  |
| Explicit request to avoid transfer | What Matters | 1.03 | 1.00–1.05 | 100 |  |  |
| *Lower odds of a potentially avoidable transfer* |  |  |  |  |  |  |
| Specialized wound care or nursing treatment on site | Mobility | 0.80 | 0.77–0.87 | 100 |  |  |
| Acute altered mental status or delirium screening trigger | Mentation | 0.85 | 0.80–0.93 | 100 |  |  |
| New or deteriorating stage 3 or 4 pressure ulcer | Mobility | 0.86 | 0.78–0.91 | 100 |  |  |
| Refusal of specific aggressive interventions | What Matters | 0.87 | 0.83–0.91 | 100 |  |  |
| Reversible delirium trigger identified and treated on site | Mentation | 0.88 | 0.85–0.93 | 100 |  |  |
| Restorative nursing or two-person assist mobilized | Mobility | 0.89 | 0.83–0.95 | 100 |  |  |
| Bedside radiography ordered to rule out fracture | Mobility | 0.92 | 0.85–0.95 | 100 |  |  |
| Acute lethargy, stupor, or difficulty arousing | Mentation | 0.93 | 0.89–0.98 | 100 |  |  |
| Deprescribing or dose reduction started on site | Medication | 0.95 | 0.88–0.98 | 100 |  |  |

*Note.* Odds ratios (OR) come from ridge-penalized logistic models with facility and resident random intercepts; they are shrunk toward 1, carry no p values, and indicate direction and relative size. Panel A: model with structured predictors only, fitted to all transfers. OR compares presence with absence for binary items and is per standard deviation for age, dementia stage, comorbidity index, oxygen flow, and respiratory rate; OR per SD standardizes every predictor so that they can be ranked together. Range and direction cover the 15 training folds of the primary scheme. Mean SHAP for provider evaluation refers to the categorical item as a whole, and several items are proxies (Supplementary Table S2). Panel B: model adding to the structured predictors the semantic similarity of the hindsight-masked notes, and of linked messages, to each of the 34 clinically framed signals, with indicators of text presence; all signals shown are from the notes; values are medians over the 15 training folds with the 2.5th to 97.5th percentile range. Shown are the signals, among the 29 with the largest odds ratios, whose direction was the same in every fold; 11 others varied in direction (agreement 60% to 80%), including six of the seven medication signals listed, and the remaining 5

### Who the narrative helped most

The text gain was largest for residents with any recorded stage of dementia (AUROC 0.604 with structured predictors and 0.658 with text; difference 0.054, p = .008) and for those aged 85 or older (0.582 and 0.646; difference 0.064, p = .018), the groups in which structured predictors did worst (Figure 2). Gains were smaller for residents aged 75 to 84 (0.019, p = .37) and for Black residents (0.021, p = .39) than for White residents (0.043, p = .001); subgroup differences were not tested formally.

**Figure 2.**
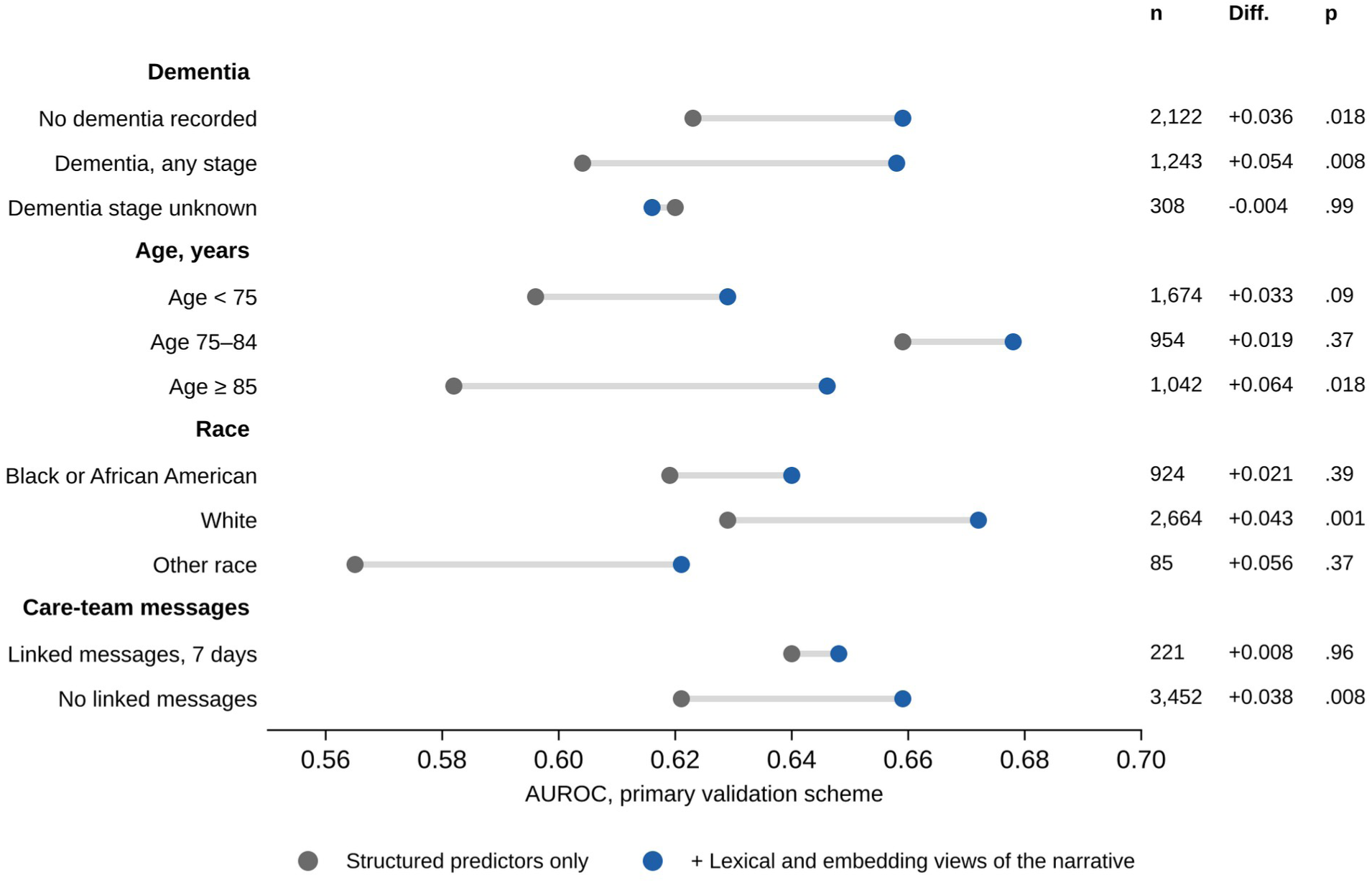
AUROC by subgroup in the primary validation scheme for structured predictors alone (grey) and with lexical and embedding views of the narrative (blue). Columns give the number of transfers, the difference in AUROC, and its nominal p value from the two-stage cluster bootstrap. Groups with fewer than 50 transfers (post-acute and other stay types) are not shown. AUROC = area under the receiver operating characteristic curve.

### Additional analyses

Counts of 4M mentions added little to structured predictors (0.630; difference 0.006, p = .47), whereas semantic similarity of the narrative to the 34 clinically framed signals did better (0.645; difference 0.020, p = .024; Figure 1C), although the direct comparison between the two did not reach nominal significance (p = .096). On the same 4M sentences, similarity gave higher AUROCs than counts, though not nominally significantly, and clearly better calibration, and the clinically framed and taxonomy anchors performed alike (Supplementary Figure S4). None of the transformer’s 4M-specific components helped (Supplementary Table S7). Among transfers with linked messages, the joint test of the message features reached nominal significance only in the 14-day window (p = .045; Supplementary Table S8), and messages describing resident or family insistence on transfer were associated with lower odds of a potentially avoidable transfer in every window (OR per SD 0.35 to 0.62). Detailed results are in the Supplementary Results.

## Discussion and Implications

In 3,673 transfers from 16 Missouri nursing homes, the narrative written about a resident’s change in condition carried information about whether the transfer would be judged potentially avoidable that the structured items of the review tool did not. The gain was modest; it held, with wider intervals, in held-out facilities and a later period, disappeared when notes were shuffled within facility, and was largest for residents living with dementia and those aged 85 or older. We read these results as evidence about what documentation captures, not as a model ready for use.

Because shuffling within a facility keeps its vocabulary, documentation habits, and avoidable share, the signal appears to lie in what was written about each event, and the narrative signals suggest what that is. Notes describing on-site wound care, a delirium trigger treated in the facility, restorative nursing, or a bedside radiograph marked transfers judged unavoidable: the facility had already used what it could do in place, echoing the MOQI finding that a lack of resources to manage the resident was the one review finding that predicted an unavoidable transfer (Popejoy et al., 2019). Notes describing a fall, family conflict over the care plan, unclear preferences, or a stated preference to treat in place marked transfers judged avoidable. A transfer that happens despite a documented wish to stay, or before anyone has established what the resident wants, is the kind a review team is likely to call avoidable. The checklist records that a fall occurred or that advance care planning was considered; the narrative records how the event unfolded and what staff did about it, which is closer to what the review team weighed.

The structured predictors agree with earlier MOQI findings: falls and telephone-only evaluation were more common, and APRN evaluation less common, among transfers judged avoidable (Popejoy et al., 2019). In-person assessment by an experienced clinician may keep in the facility the residents who can be managed there, so that the transfers that still happen are more often necessary. Resident or family insistence on transfer marked unavoidable transfers in the care-team messages, matching the earlier observation that such requests were more common when transfers were judged unavoidable (Popejoy et al., 2019).

The narrative helped most where the structured items helped least. For residents with dementia and those aged 85 or older, structured predictors reached AUROCs of only 0.58 to 0.60. Transfer carries particular risks for residents living with dementia (Powell et al., 2023), and the checklist records their diagnoses but says little about how a change looked against their usual state, which is what nurses describe in a note. The smaller gain for Black residents, and the absence of a gain where dementia stage was not recorded, deserve attention in further development, because a tool that works less well for some groups could widen existing differences in care.

The analyses hold two lessons for organizations adopting the 4Ms. First, counting 4M mentions captured little, whereas representing what the text says did somewhat better; sentences with a 4M mention, about two thirds of the note text, predicted no better than the rest, which suggests that the 4Ms are the vocabulary nurses use to describe a change in condition rather than a separable signal. Second, a 4M-structured transformer with 3.4 million parameters did no better than logistic regression on about 2,900 training transfers per fold and was less well calibrated; at the scale of most nursing home studies, simpler and more transparent models are preferable (Christodoulou et al., 2019; Grinsztajn et al., 2022; Van Calster et al., 2019). Care-team messages, linked to only 6% of transfers, added little to the notes.

## Implications for practice and policy

An AUROC of 0.66 is too low for deciding whether an individual resident should be transferred, and net benefit over flagging every transfer was small (Vickers & Elkin, 2006). The realistic use is in quality improvement: ranking completed transfer reviews by their likelihood of revealing a missed opportunity, so that limited review effort goes where it is most likely to pay off. That aim is worth testing, given that training and support for INTERACT did not significantly reduce hospitalizations in a randomized implementation trial (Kane et al., 2017).

For practice, the findings point to in-person evaluation of a change in condition by a clinician who knows the resident, particularly after a fall, rather than telephone-only contact; to eliciting and recording What Matters before a crisis and revisiting it when condition changes; and to narrative documentation of how a change was assessed and managed, which carries information that checklists do not, especially for residents living with dementia. For policy, review teams treated transfers driven by resident or family insistence as unavoidable, and avoidability judgments vary with the reviewer (Lamb et al., 2011). Quality measures built on potentially avoidable hospitalizations should be read with this in mind, so that facilities are not penalized for honoring a resident’s choice. The association between APRN evaluation and transfers judged necessary is consistent with the MOQI results that supported placing advanced practice nurses in nursing homes (Rantz et al., 2017; Vogelsmeier et al., 2021), and with payment and staffing models that sustain on-site clinical capacity.

## Limitations

The most important limitation is that the notes and the avoidability judgment came from the same review process. The hindsight mask removed explicit statements that a transfer had occurred, and unmasking the notes made no difference, but a reviewer’s view of a transfer may shape how it is described in subtler ways, so the findings need confirmation with notes written before the transfer, such as nursing progress notes. The outcome is itself a judgment that varies with the reviewer (Lamb et al., 2011; Popejoy et al., 2019). The data come from 16 nursing homes in one state, each with an embedded APRN, between 2016 and 2020, and the latest 30% of transfers, used for temporal validation, include the first months of the COVID-19 pandemic. Many structured items were proxies built from a review form; vital signs were missing for more than a third of transfers, and checklist items left blank were read as absent. The recognizer mapped 90% of 4M mentions only to the M level, so the taxonomy-based analyses used little of the taxonomy’s detail, and the two 4M anchor sets differed in balance as well as framing (18 of the 34 taxonomy anchors were Medication branches and 3 were What Matters). We report many comparisons with nominal p values, and the models have not been validated outside MOQI.

## Conclusion

In this proof-of-concept study, narratives about nursing home residents’ changes in condition carried event-specific information about whether a hospital transfer would be judged potentially avoidable, beyond the structured items of a review checklist, most of all for residents living with dementia and the oldest residents. Discrimination was modest, so the immediate use is in focusing quality-improvement review rather than guiding individual decisions. The next step is to test these findings on notes written at the time of the transfer decision, in nursing homes outside MOQI, before any clinical use.

## Supporting information

Supplementary Methods, Results, Tables S1-S8 and Figures S1-S4

## Acknowledgments

We thank the MOQI team and the staff, residents, and families of the participating nursing homes.

## Data availability

Due to the presence of potentially identifiable clinical information and institutional data use agreements, the dataset cannot be publicly shared. Requests for data access will be reviewed on a case-by-case basis and require a signed data use agreement with the corresponding institution. The analytic methods are described in the Research Design and Methods and Supplementary Material, and the analysis code will be made available in the GitHub repository Predicting_Avoidable_Hospitalization upon publication. This study was not preregistered.

