## Supplementary Methods, Results, Tables S1-S8 and Figures S1-S4 for "Narrative Documentation, the Age-Friendly 4Ms, and Potentially Avoidable Nursing Home Hospital Transfers"

*for*


**Contents.** Supplementary Methods; Supplementary Results; Supplementary Tables S1 to S8; Supplementary Figures S1 to S4; Supplementary References. Abbreviations are defined in each table note.

### Supplementary Methods

#### Design, Setting, and Sample

We conducted a retrospective secondary analysis of transfer review records from MOQI, a Centers for Medicare & Medicaid Services demonstration project in 16 nursing homes in and around a large Midwestern city, each with a full-time APRN (Popejoy et al., 2019; Rantz et al., 2017). For every hospital transfer of an enrolled resident from October 1, 2016, to September 30, 2020, the APRN completed a slightly adapted version of the INTERACT Quality Improvement Tool for Review of Acute Care Transfers, version 3.0, through chart review and interviews with nursing staff, and entered it in an electronic survey (Popejoy et al., 2019). The tool has five sections: resident characteristics and risk factors, the acute change in condition, actions taken before the transfer, the transfer itself, and opportunities for improvement. Powell et al. (2026) analyzed the same records.

The analytic sample comprised 3,673 transfers with a recorded avoidability determination among 1,721 residents; one transfer had no recorded facility. Because resident identification numbers were entered by hand and some were shared, residents were identified by combining the number with name and date of birth. In all, 739 residents had two or more transfers (mean 2.1 per resident), and 8 moved between facilities (Supplementary Table S1). The University of Missouri Institutional Review Board approved the study under the same protocol as Powell et al. (2026), #2009109. We followed the TRIPOD+AI reporting guideline (Collins et al., 2024).

#### Outcome

The outcome was the review team's yes-or-no answer to the question “Was the transfer potentially preventable (avoidable)?”; following Popejoy et al. (2019), we use the term avoidable. Each month the APRN, the project coordinator, and the APRN supervisor reviewed all completed tools and agreed on the determination, using the Five Whys root cause technique (Popejoy et al., 2019).

#### Structured Predictors

Predictors were limited to information about the resident and the events before the transfer, taken from the first three sections of the tool. We never used the sections describing the transfer, its outcome, or improvement opportunities, because they record or follow the avoidability reasoning, nor items in the earlier sections that explain the transfer rather than describe the situation before it (other contributing factors, and the reasons the APRN or registered nurse did not examine or was not consulted about the resident). Advance directive status, including directives modified or newly created for this change in condition, was retained as coded. The 78 structured columns came from 70 features in a predefined dictionary (Supplementary Table S2) covering demographics, comorbidities, cognitive and functional status, prior hospital use, nursing assistant observations, falls and skin changes, vital signs, acute symptoms, laboratory findings, medications, advance care planning, and the use of INTERACT tools and provider evaluation, together with checklist items describing the 4Ms (altered mental status, behavioral symptoms, presumed delirium, history of falls or fractures, medication review, and consideration of advance care planning). Where the tool recorded only whether something happened, such as a reported fall rather than a count of falls, the feature is a binary proxy.

Race and ethnicity were recorded on the tool as a single item with seven categories (American Indian or Alaska Native; Asian; Black or African American; Hispanic or Latino; Native Hawaiian or Other Pacific Islander; White; and other or multiracial). Categories with fewer than 2% of transfers were pooled as other, leaving Black or African American, White, and other. The tool did not record sex or gender, so neither could be described or examined.

All preprocessing was fitted on the training data of each fold only. Binary items with missing values were set to the training mode; continuous, ordinal, and count items were set to the training median or a fixed clinical reference value and standardized; and a missing-value indicator was added for any item missing in at least 1% of training transfers. Categorical items were one-hot encoded, with levels below 2% pooled. Checklist items left blank were coded as absent, the usual convention for checklists.

#### Narrative Notes and Care-Team Messages

Narrative notes came from the tool's 14 free-text items in its first three sections (Supplementary Table S3). The description of the change that led to the transfer was completed for 95.2% of transfers and the description of how it was evaluated and managed for 89.3%; three items were never used, and 3,670 transfers (99.9%) had at least one note. Because the notes were written during review, some could state that the transfer had happened. We therefore applied a strict hindsight mask before analysis, removing only text that explicitly indicated a transfer had occurred (for example, a statement that the resident was sent to the hospital) and leaving descriptions of the clinical situation intact. Unmasked notes were used only in a sensitivity analysis.

Care-team messages came from a secure messaging platform used by nursing home staff and providers to communicate about residents (Powell et al., 2023, 2026). The 30,061 messages concerned 593 residents, 590 of whom were linked to transfer records. A message was attached to a transfer only if it was sent within a window ending the day before the transfer day. With the primary 7-day window, 221 transfers (6.0%) had a linked message; with 14-, 30-, and 60-day windows, 290, 384, and 487 did.

#### Text and 4M Representations

Two representations captured the narrative as a whole. In the first, each note field and each message was encoded with a frozen clinical language model, BioClinical-ModernBERT (Sounack et al., 2025); the note-field vectors of a transfer were averaged, as were the vectors of its linked messages, and reduced by principal component analysis to 16 note components and 8 message components, with an indicator for linked messages. The second combined three views of the full masked narrative: word-frequency (term frequency-inverse document frequency) features reduced by singular value decomposition to 32 dimensions, encoder embeddings reduced to 16 dimensions, and the highest similarity of any sentence to each of seven care-process descriptions, such as resident or family insistence on transfer or the limits of on-site capability, computed with Clinical ModernBERT (Lee et al., 2025). Messages were represented separately in the same way, with an indicator of whether any text was present. Both representations also included 4M mention counts.

Other representations captured 4M information specifically. A 4M entity recognizer that we developed previously, a BioClinicalBERT model (Alsentzer et al., 2019) fine-tuned to identify spans referring to each M, found the mentions; a rule-based context step classified each as affirmed, negated, uncertain, or about another person. Each mention was mapped to an expert 4M taxonomy of 396 concepts (45 What Matters, 19 Medication, 260 Mentation, and 72 Mobility; Farmer et al., 2025), first by exact match to a concept label or synonym and otherwise by cosine similarity of SapBERT embeddings (Liu et al., 2021) restricted to concepts of the same M (threshold 0.80); mentions below the threshold were assigned to their M. The recognizer found 25,681 mentions in 3,407 transfers, of which 94.8% were affirmed; 9.5% mapped to a specific concept, all by exact match, and none reached the similarity threshold. Mentions entered models as confidence-weighted counts for each M and assertion, plus the presence of the most frequent affirmed concepts.

Because counts discard context, we also measured how closely the text resembled reference descriptions of 4M content (anchors) in two sets of 34. Taxonomy anchors were the top branches under each M, with subtrees of more than 30 nodes split into their children (18 Medication, 7 Mobility, 6 Mentation, and 3 What Matters anchors), each being the average embedding of the concepts in its subtree. Clinically framed signals were 34 4M situations from our earlier models (8 What Matters, 8 Medication, 9 Mentation, and 9 Mobility), each defined by a name, a description, and example phrases, such as a fall without injury with stable vital signs. Anchors and text were embedded with Clinical ModernBERT. Applying both sets to the same 4M content, the sentences containing an affirmed 4M mention, either as similarity or as counts of sentences closest to each anchor, separated how 4M content is framed from how it is represented. Similarity was also computed for the whole narrative, the mention spans alone, and the sentences without a 4M mention.

#### Models

The main models were ridge-penalized logistic regression models with random intercepts for facility and resident, which account for repeated transfers of the same resident and for differences between nursing homes. The penalty was chosen by cross-validation within the training data, grouped to match the validation scheme; the random-effect variances were estimated by expectation-maximization on the structured model of each training set and shared by every model in that fold. Predictions for unseen residents or facilities set their random effect to zero and were attenuated to the population-average scale. The reference model used structured predictors only, and each text model added one representation to the same predictors. As a check on model form, we fitted gradient-boosted trees (XGBoost; Chen & Guestrin, 2016) with the same random effects.

The transformer, designed for this study, treats each structured field, note field, 4M concept mention, and message summary as a token, with concept tokens taking the embedding of the matched taxonomy concept. Four attention heads in the early layers are each restricted to one M, attention is biased by the relations between concepts in the taxonomy, and facility and resident random effects are included; the model has 3.4 million parameters. Training settings were chosen by validation loss within the training data only, probabilities were recalibrated on held-out training data, and predictions for unseen residents or facilities used the population-average random effect adjusted for the variance of the unseen effects. Ablations removed the domain-restricted heads, the taxonomy bias, the concepts, or the messages, or replaced the taxonomy with a random tree of the same size. Because most concepts mapped only to the M level, two further variants gave each concept token the embedding of its sentence, added to or in place of the concept embedding.

#### Validation and Performance Measures

In the primary validation scheme, test folds contained residents and facilities not seen in training (5 folds, repeated 3 times); the 57 transfers of residents who moved between facilities could not be assigned to such folds, leaving 3,616 transfers. Secondary schemes held out whole facilities (5 folds, repeated twice), held out residents within known facilities (5 folds, repeated 3 times), or trained on the earlier 70% of transfers and tested on the latest 30% (1,102 transfers), excluding from training any resident who appeared in the test period. Predictions were averaged across repeats.

We report the area under the receiver operating characteristic curve (AUROC), the area under the precision-recall curve, the Brier score, the calibration slope and intercept, facility-level AUROC pooled by random-effects meta-analysis with its $I^2$ statistic, and net benefit at threshold probabilities from 0.1 to 0.5 (Vickers & Elkin, 2006). Learning curves refitted each model on 25%, 50%, 75%, and 100% of each training fold. Confidence intervals and paired differences came from a two-stage cluster bootstrap with 1,000 replicates, resampling facilities and then residents. All p values are nominal and are not adjusted for multiple comparisons; we interpret each comparison on its own and make no claim of overall significance.

#### Controls, Message Test, Missing Data, and Interpretation

Two controls tested whether the text gain was genuine. All text features were shuffled among transfers within the same facility, which keeps each facility's documentation style but breaks the link between a note and its transfer, and models were refitted with unmasked notes. The incremental value of the messages was tested in each window among transfers with linked messages, by adding 11 message features (4M mention counts for each M and similarity to the seven care-process descriptions) to a cross-fitted risk score from the structured and note predictors, with a joint Wald test using standard errors clustered by resident.

We examined the missing-data mechanism of the structured predictors with Little's (1988) test for data missing completely at random on the 10 continuous and ordinal columns with at least 1% missing. For each column with at least 20 missing values, a logistic model of its missing-value indicator on the other observed predictors was compared with an intercept-only model (likelihood-ratio test and resident-grouped cross-validated AUROC), the outcome was then added, and dependence on facility was tested with a chi-square test. In sensitivity analyses, a structured ridge model was refitted without missing-value flags, without predictors missing for more than 20% of transfers, and with regression-based imputation, and imputed values were shifted by −1 to +1 SD (binary items by up to 0.5 probability points), jointly and one column at a time.

For interpretation, we report odds ratios from the penalized models, which are shrunk toward 1 and indicate direction and relative strength, with their range across the 15 training folds of the primary scheme and the share of folds agreeing in sign. For structured predictors they come from the structured-only model fitted to all transfers. For the narrative they come from a model adding similarity of the notes and messages to the 34 clinically framed signals, with text-presence indicators, and are medians across training folds. Odds ratios were not computed for word-frequency or embedding components, which have no clinical meaning and whose orientation differs across folds; their contribution was judged by discrimination and the two controls. We compared the ranking of structured predictors with SHAP values (Lundberg & Lee, 2017) from gradient-boosted trees fitted on the same folds, and summarized performance by dementia status, age group, and race.

Analyses were done in Python 3.14.7 with NumPy (≥1.26), pandas (≥2.2), SciPy (≥1.11), scikit-learn (≥1.4), XGBoost (≥2.0), PyTorch (≥2.2), and Hugging Face Transformers (≥4.51); figures were drawn with Matplotlib (≥3.8). Note text never left the secure analysis environment, and facilities are reported only by letter.

### Supplementary Results

#### Sample Characteristics

Care teams judged 1,851 of the 3,673 transfers (50.4%) potentially avoidable (Table 1). The median age at transfer was 76 years, 25.2% of transfers were of Black residents and 72.5% of White residents, 98.3% were of long-stay residents, and 43.3% involved a do-not-resuscitate order. Most characteristics differed little between the groups, including do-not-resuscitate orders, heart failure, diabetes, and use of an INTERACT tool. The larger differences concerned what prompted the transfer and how it was handled. A fall was reported before 19.1% of avoidable transfers and 7.3% of the others (standardized mean difference 0.35, the largest), and telephone was the highest level of provider evaluation for 63.6% and 48.7%. APRN examination or consultation (28.9% vs 39.1%), an in-person physician visit (5.5% vs 9.9%), and hemodialysis (6.2% vs 10.5%) were less common among avoidable transfers, and these residents were slightly older (median 78 vs 74 years).

Facilities differed widely (Supplementary Table S4). They contributed 54 to 517 transfers, and their avoidable share ranged from 13.9% to 66.7%; do-not-resuscitate orders ranged from 1.9% to 96.3% of transfers and telephone-only evaluation from 23.5% to 81.9%. One facility accounted for 106 of the 221 transfers with linked messages and had a low avoidable share (27.6%).

Missing values were confined to 13 structured columns, chiefly vital signs (35% to 47% of transfers), oxygen flow (80%), glucose (93%), and dementia stage (8%). Missingness was not completely at random (Little's $\chi^2 = 711$, $df = 256$, $p < .001$) but was largely explained by facility and the other recorded items (cross-validated AUROC for predicting missingness 0.61 to 0.79). Vital signs were missing more often when the transfer was judged unavoidable (temperature, for example, 41.8% vs 33.8%), but the outcome added no information about missingness once the other items were accounted for ($p \geq .08$). Alternative handling of missing values changed the AUROC of the structured model by 0.002 or less, and shifting the imputed values by up to 1 SD changed it by at most 0.003 (Supplementary Table S5).

#### Transformer

In the primary scheme, structured predictors alone gave an AUROC of 0.625 (95% CI 0.591–0.661; Table 2). The transformer did not improve on it (AUROC 0.627; difference 0.002, 95% CI −0.026 to 0.036, $p = .87$) and was less well calibrated (slope 0.79 against 0.85). Fitting the transformer to the residual of the regression score lowered its AUROC to 0.582.

#### Narrative Notes and Discrimination

Narrative embeddings with 4M counts raised the AUROC of the regression model to 0.649 (difference 0.024, 95% CI 0.003–0.044, $p = .024$), and lexical and embedding views of the full narrative raised it to 0.660 (difference 0.035, 95% CI 0.008–0.060, $p = .010$; Figure 1A). Gradient-boosted trees gave similar results (0.619 without text and 0.647 with it). The ordering held in the other schemes, with wider intervals (Supplementary Figure S1): 0.619 against 0.645 with whole facilities held out ($p = .08$), 0.686 against 0.714 with residents held out within known facilities ($p = .008$), and 0.617 against 0.644 in the latest 30% of transfers ($p = .12$). Discrimination was highest when the model had seen the facility. The text regression models leveled off after about half of the training data, whereas the transformer was still improving (Supplementary Figure S3).

The best text model was also the best calibrated (Table 2B), with a calibration slope of 0.95 and a Brier score of 0.230, against 0.85 and 0.241 for structured predictors. Its facility-level AUROCs pooled to 0.667, with substantial heterogeneity between facilities ($I^2 = 72\%$). Its net benefit was similar to that of flagging every transfer at thresholds of 0.1 and 0.2 and exceeded it from 0.3 upward; at 0.4 it was 0.203, against 0.190 for structured predictors and 0.169 for flagging every transfer (Supplementary Figure S2).

#### Is the Narrative Signal Specific to the Transfer?

Shuffling the text among transfers in the same facility removed the gain (Figure 1B). With shuffled text the best text model reached 0.612, no better than structured predictors (difference −0.013, $p = .12$), and real text beat shuffled text by 0.048 (95% CI 0.013–0.080, $p = .010$); the narrative embedding model behaved the same way (real minus shuffled 0.041, $p = .004$). The transformer collapsed with shuffled text (0.455). Unmasked notes gave the same AUROC as masked notes for both regression models (differences 0.000, $p \geq .84$). Supplementary Table S6 lists every paired comparison.

#### What Distinguished Potentially Avoidable Transfers

A reported fall had the strongest association with a potentially avoidable transfer (odds ratio [OR] 1.89; Table 3A), and trauma (1.74), reduced intake or dehydration symptoms noted by nursing assistants (1.49), as-needed respiratory medication (1.37), and telephone as the highest level of provider evaluation (1.36) leaned the same way, as did older age and more advanced dementia. Consideration of advance care planning (0.72), hemodialysis (0.73), APRN examination or consultation (0.74), use of an INTERACT tool (0.80), and higher oxygen flow and respiratory rate at transfer pointed the other way. All but one predictor kept its direction in every training fold, and the ranking agreed closely with SHAP importance from gradient-boosted trees (Spearman $\rho = 0.84$).

Among the narrative signals, 18 of the 29 strongest kept the same direction in every fold (Table 3B). Notes resembling a fall, family conflict over the care plan, a preference to treat in place, a psychiatric consultation, severe agitation, unclear care preferences, or an explicit request to avoid transfer were associated with higher odds of a potentially avoidable transfer (ORs per SD 1.03 to 1.15). Notes resembling on-site wound care, delirium screening or a reversible cause of delirium treated on site, a worsening pressure ulcer, refusal of aggressive interventions, restorative nursing, bedside radiography, lethargy, or deprescribing were associated with lower odds (0.80 to 0.95). Most medication signals varied in direction across folds. These associations describe how the documentation of the two kinds of transfer differs; they are not estimates of cause.

#### Who the Narrative Helped Most

The text gain was largest for residents with any recorded stage of dementia (AUROC 0.604 with structured predictors and 0.658 with text; difference 0.054, $p = .008$) and for those aged 85 or older (0.582 and 0.646; difference 0.064, $p = .018$), the groups in which structured predictors did worst (Figure 2). Gains were smaller for residents aged 75 to 84 (0.019, $p = .37$) and for Black residents (0.021, $p = .39$) than for White residents (0.043, $p = .001$); subgroup differences were not tested formally. There was no gain where dementia stage was not recorded (−0.004) or among transfers with linked messages (0.008).

#### Representing 4M Information

Counts of 4M mentions added little to structured predictors (0.630; difference 0.006, $p = .47$; Figure 1C), whereas semantic similarity of the whole narrative to the 34 clinically framed signals did better (0.645; difference 0.020, 95% CI 0.002–0.037, $p = .024$), although the direct comparison between the two did not reach nominal significance (difference 0.014, $p = .096$). The best text model already contained the 4M counts, and adding the 34-signal similarities to it changed its AUROC by 0.001. Applied to the same 4M sentences, which made up a median of 63% of the note text, similarities gave higher AUROCs than counts for both the taxonomy anchors (0.636 vs 0.627) and the clinical signals (0.639 vs 0.625), but the paired differences were not nominally significant ($p = .38$ and $.13$), and the count versions were poorly calibrated (slopes

0.60 and 0.63, against 0.91 and 0.93; Supplementary Figure S4). Framing mattered less: the clinical signals and the taxonomy anchors differed by $-0.002$ to 0.008 ($p \geq .08$). Sentences with a 4M mention predicted no better than sentences without one (0.639 vs 0.638, $p = .93$).

#### Transformer Components and Care-Team Messages

None of the transformer's 4M-specific components helped (Supplementary Table S7). Replacing the taxonomy with a random tree, removing the taxonomy attention bias, or removing the domain-restricted heads changed the AUROC by 0.006 to 0.018 in favor of the simpler version ($p \geq .13$), and contextual concept embeddings changed it by 0.007 to 0.018 ($p \geq .23$). Removing the concept tokens lowered the AUROC by 0.129 ($p = .001$), and the transformer given only structured fields reached 0.481.

Among the 218 transfers with linked messages and predictions in the primary scheme, the narrative embedding model, which includes the message components, reached 0.664 against 0.640 for structured predictors ($p = .73$), and the transformer did better without message tokens than with them (0.674 vs 0.626). Adding the 11 message features to the cross-fitted base score gave joint Wald $\chi^2$ values of 15.4 to 20.0 (11 df), with $p = .045$ for the 14-day window and $p = .086$ to .16 for the others (Supplementary Table S8); the cohorts are nested, and the two shorter windows had fewer than 10 outcome events per parameter. Messages describing resident or family insistence on transfer were associated with lower odds of a potentially avoidable transfer in every window (OR per SD 0.35 to 0.62).

### Supplementary Table S1

*Data Sources and Analytic Samples*

| Source | What it contains | Size | Use in this study |
| --- | --- | --- | --- |
| Transfer review tool (MOQI-adapted INTERACT Acute Care Transfers tool, version 3.0; electronic survey) | One record per hospital transfer, completed by the facility APRN from chart review and staff interviews; 5 sections | 3,673 transfers; 1,721 residents; 16 nursing homes (1 transfer without a facility code) | Sections 1–3: predictors. Section 5, first item: outcome. All other Section 4–5 items excluded; the transfer date used only for timing |
| Outcome | "Was the transfer potentially preventable (avoidable)?" (yes/no), agreed in monthly team review | 1,851 yes (50.4%); 1,822 no | Outcome |
| Structured predictors | Checklist, numeric, and coded items from Sections 1–3 | 70 features, 78 model columns (Supplementary Table S2) | All models |
| Narrative notes | 14 free-text items from Sections 1–3 (Supplementary Table S3), hindsight-masked | 3,670 transfers (99.9%) with at least one note | Text models |
| Care-team messages | Secure messages among nursing home staff and providers, linked by resident ID and name; only messages sent before the transfer day | 30,061 messages about 593 residents (590 linked). Transfers with $\geq 1$ message: 221 (7-day window), 290 (14), 384 (30), 487 (60) | Text models; incremental-value test |
| 4M concept mentions | Spans recognized by a fine-tuned BioClinicalBERT 4M model, with assertion status, mapped to the expert 4M taxonomy | 25,681 mentions in 3,407 transfers; 94.8% affirmed; 9.5% mapped to a specific concept, 90.5% to the M only | 4M concept models; transformer |
| Expert 4M taxonomy | Ontology of 4M concepts with parent–child relations | 396 concepts: What Matters 45, Medication 19, Mentation 260, Mobility 72; depth 5 | Concept mapping; taxonomy anchors (34); transformer attention bias |
| Clinically framed 4M signals | 34 situations defined by name, description, and example phrases | What Matters 8, Medication 8, Mentation 9, Mobility 9 | Semantic 4M representation |

*Note.* APRN = advanced practice registered nurse. Message counts are for the 7-day window unless stated.

### Supplementary Table S2

*Structured Predictors: Source Items, Definitions, and Distribution by Outcome*

| Domain | Feature | Survey items | Definition | Type | All | Potentially avoidable | Not avoidable | SMD | Missing, % |
|---|---|---|---|---|---|---|---|---|---|
| Demographics and stay | Age, years | Q4_4 (Q6 DOB fallback) | age in years at transfer | continuous | 76.0 [66.0, 86.0] | 78.0 [67.0, 87.0] | 74.0 [65.0, 84.0] | 0.21 | 0.08 |
| Demographics and stay | Race: Black or African American | Q5 | one-hot; categories <2% pooled into 'other'; missing → 'unknown' | binary | 924 (25.2%) | 496 (26.8%) | 428 (23.5%) | 0.08 | 0.00 |
| Demographics and stay | Race: other | Q5 | one-hot; categories <2% pooled into 'other'; missing → 'unknown' | binary | 85 (2.3%) | 45 (2.4%) | 40 (2.2%) | 0.02 | 0.00 |
| Demographics and stay | Race: White | Q5 | one-hot; categories <2% pooled into 'other'; missing → 'unknown' | binary | 2664 (72.5%) | 1310 (70.8%) | 1354 (74.3%) | −0.08 | 0.00 |
| Demographics and stay | Goal of stay: post-acute | Q8 | 1 post-acute, 2 long-stay, 3 other; default 2 | binary | 43 (1.2%) | 19 (1.0%) | 24 (1.3%) | −0.03 | 0.00 |
| Demographics and stay | Goal of stay: long-stay | Q8 | 1 post-acute, 2 long-stay, 3 other; default 2 | binary | 3609 (98.3%) | 1823 (98.5%) | 1786 (98.0%) | 0.04 | 0.00 |
| Demographics and stay | Goal of stay: other | Q8 | 1 post-acute, 2 long-stay, 3 other; default 2 | binary | 21 (0.6%) | 9 (0.5%) | 12 (0.7%) | −0.02 | 0.00 |
| Demographics and stay | Days since most recent admission | Q7 (+ transfer date from Q55) | days from most recent admission to transfer | continuous | 190.0 [47.5, 567.5] | 206.0 [50.5, 600.0] | 180.5 [45.0, 539.0] | −0.01 | 1.25 |
| Comorbidities | Congestive heart failure | Q9, Q12_7, Q15_4 | any CHF selection | binary | 1241 (33.8%) | 620 (33.5%) | 621 (34.1%) | −0.01 | 0.00 |
| Comorbidities | COPD or asthma | Q9, Q12_4, Q15_6 | any COPD selection (asthma has no checkbox in Q12/Q15) | binary | 948 (25.8%) | 483 (26.1%) | 465 (25.5%) | 0.01 | 0.00 |
| Comorbidities | Chronic kidney disease stage | Q12_5, Q12_53, Q12_54, Q15_5, Q15_9, Q15_12 | 0 none, 1 CKD (stage not recorded), 5 ESRD/hemodialysis | ordinal, proxy | 0.0 [0.0, 1.0] | 0.0 [0.0, 1.0] | 0.0 [0.0, 1.0] | −0.15 | 0.00 |
| Comorbidities | Hemodialysis | Q12_54, Q15_12 | hemodialysis selected | binary | 306 (8.3%) | 115 (6.2%) | 191 (10.5%) | −0.15 | 0.00 |
| Comorbidities | Diabetes | Q9, Q12_10, Q15_8 | any diabetes selection | binary | 1639 (44.6%) | 804 (43.4%) | 835 (45.8%) | −0.05 | 0.00 |
| Comorbidities | History of sepsis | Q12_55, Q18, Q20 (text) | sepsis at admission, or sepsis/bacteremia mentioned in the prior-hospitalization narratives | binary, proxy | 365 (9.9%) | 182 (9.8%) | 183 (10.0%) | −0.01 | 0.00 |
| Comorbidities | Active cancer treatment | Q15_3 | cancer on active chemo/radiation selected | binary | 58 (1.6%) | 21 (1.1%) | 37 (2.0%) | −0.07 | 0.00 |
| Comorbidities | Comorbidity index (partial Charlson) | Q9, Q12, Q15 | partial Charlson: CHF, COPD, dementia, diabetes, CVA (1 each); paraplegia/paralysis, renal disease, active cancer (2 | continuous, proxy | 2.0 [1.0, 4.0] | 2.0 [1.0, 4.0] | 2.0 [1.0, 4.0] | −0.06 | 0.00 |

| Domain | Feature | Survey items | Definition | Type | All | Potentially avoidable | Not avoidable | SMD | Missing, % |
|---|---|---|---|---|---|---|---|---|---|
| | | | each) | | | | | | |
| Comorbidities | Nine or more medications | Q15_14 | 1 if '9 or more medications' ticked (count not collected) | binary, proxy | 2682 (73.0%) | 1336 (72.2%) | 1346 (73.9%) | −0.04 | 0.00 |
| Cognitive and functional status | Dementia stage | Q16 (+ Q12_8, Q15_7) | 0 no dementia, 1 early, 2 middle, 3 late, 4 final; stage missing while dementia ticked → median | ordinal | 0.0 [0.0, 2.0] | 0.0 [0.0, 2.0] | 0.0 [0.0, 2.0] | 0.17 | 8.39 |
| Cognitive and functional status | Dysphagia | Q12_11 | dysphagia selected | binary | 515 (14.0%) | 287 (15.5%) | 228 (12.5%) | 0.09 | 0.00 |
| Prior hospital use | Hospitalized in 30 days before admission | Q17 | hospitalized in the 30 days before the latest admission (Yes=2) | binary, proxy | 806 (22.0%) | 391 (21.1%) | 415 (22.9%) | −0.04 | 0.22 |
| Prior hospital use | Prior emergency or hospital visits, 12 months | Q19, Q20 (text) | 0 if No; else max(1, number of dates written in Q20) | count, proxy | 0.0 [0.0, 2.0] | 0.0 [0.0, 2.0] | 0.0 [0.0, 2.0] | 0.01 | 0.14 |
| Nursing assistant observations | Decreased food or fluid intake | Q24_13 | 1 if decreased food/fluid intake reported | binary, proxy | 254 (6.9%) | 139 (7.5%) | 115 (6.3%) | 0.05 | 0.00 |
| Nursing assistant observations | Reduced intake or dehydration symptoms | Q24_13, Q24_46 | 1 if reduced intake or dehydration symptoms reported | binary, proxy | 308 (8.4%) | 176 (9.5%) | 132 (7.2%) | 0.08 | 0.00 |
| Nursing assistant observations | Decline in function or mobility | Q24_14 | 1 if function/mobility decline reported | binary, proxy | 351 (9.6%) | 187 (10.1%) | 164 (9.0%) | 0.04 | 0.00 |
| Nursing assistant observations | New or increased incontinence | Q24_49, Q24_29 | new/increased incontinence or urinary incontinence | binary | 45 (1.2%) | 32 (1.7%) | 13 (0.7%) | 0.09 | 0.00 |
| Recent changes | Weight loss | Q24_30 | 1 if weight loss reported | binary, proxy | 11 (0.3%) | 7 (0.4%) | 4 (0.2%) | 0.03 | 0.00 |
| Recent changes | Fall reported | Q24_11 | 1 if a fall is reported | binary, proxy | 487 (13.3%) | 354 (19.1%) | 133 (7.3%) | 0.35 | 0.00 |
| Recent changes | New or worsening skin wound or ulcer | Q24_25 | 1 if new/worsening skin wound or ulcer reported | binary, proxy | 132 (3.6%) | 61 (3.3%) | 71 (3.9%) | −0.03 | 0.00 |
| Vital signs at transfer | Temperature, maximum | Q23_1 | temperature (F; Celsius entries converted) | continuous | 98.0 [97.4, 98.9] | 98.0 [97.4, 98.8] | 98.0 [97.5, 98.9] | −0.02 | 37.76 |
| Vital signs at transfer | Heart rate, maximum | Q23_3 | pulse (bpm), plausible 20-250 | continuous | 84.0 [72.0, 98.0] | 82.0 [72.0, 97.0] | 85.0 [74.0, 100.0] | −0.14 | 35.09 |
| Vital signs at transfer | Respiratory rate, maximum | Q23_2 | respiratory rate, plausible 4-80 | continuous | 20.0 [18.0, 22.0] | 20.0 [18.0, 22.0] | 20.0 [18.0, 22.0] | −0.13 | 38.69 |
| Vital signs at transfer | Systolic blood pressure, minimum | Q23_4 | systolic BP, plausible 40-300 | continuous | 130.0 [112.0, 147.5] | 130.0 [112.0, 148.0] | 129.0 [111.0, 146.0] | 0.04 | 35.77 |
| Vital signs at transfer | Shock index, maximum | Q23_3, Q23_4 | pulse / systolic BP | continuous | 0.6 [0.5, 0.8] | 0.6 [0.5, 0.8] | 0.6 [0.5, 0.8] | −0.14 | 37.49 |
| Vital signs at transfer | Oxygen saturation, minimum | Q23_5 | SpO2 %, plausible 50-100 | continuous | 94.0 [90.5, 96.0] | 94.0 [91.0, 96.0] | 94.0 [90.0, 96.0] | 0.01 | 47.10 |
| Vital signs at transfer | Oxygen flow at | Q23_6 | oxygen L/min (baseline = | continuous | 2.0 [0.0, 3.0] | 2.0 [0.0, 3.0] | 2.0 [1.9, 3.0] | −0.24 | 80.04 |

| Domain | Feature | Survey items | Definition | Type | All | Potentially avoidable | Not avoidable | SMD | Missing, % |
|---|---|---|---|---|---|---|---|---|---|
| | transfer | | room air = 0) | | | | | | |
| Vital signs at transfer | Glucose, maximum | Q23_7 | blood glucose mg/dL, plausible 20-900 | continuous | 159.0 [115.0, 232.0] | 161.5 [117.5, 249.2] | 153.0 [111.0, 211.0] | 0.09 | 93.11 |
| Vital signs at transfer | Hypoglycemia | Q23_7, Q26_450 | glucose < 70 or 'blood sugar (low)' ticked | binary | 55 (1.5%) | 26 (1.4%) | 29 (1.6%) | −0.02 | 0.00 |
| Acute symptoms | Fall without trauma | Q24_11, Q24_27 | fall ticked without 'trauma' ticked (fracture not observable) | binary, proxy | 404 (11.0%) | 288 (15.6%) | 116 (6.4%) | 0.30 | 0.00 |
| Acute symptoms | New or worsening edema | Q24_10 | new or worsening edema | binary | 103 (2.8%) | 60 (3.2%) | 43 (2.4%) | 0.05 | 0.00 |
| Acute symptoms | New or increased cough | Q24_32 | new or increased cough | binary | 120 (3.3%) | 66 (3.6%) | 54 (3.0%) | 0.03 | 0.00 |
| Acute symptoms | Costovertebral angle tenderness | Q24_45 | costovertebral angle tenderness | binary | 1 (0.0%) | 0 (0.0%) | 1 (0.1%) | −0.03 | 0.00 |
| Laboratory and diagnostics | High white blood cell count | Q26_461 | WBC high | binary | 179 (4.9%) | 83 (4.5%) | 96 (5.3%) | −0.04 | 0.00 |
| Laboratory and diagnostics | Abnormal kidney function | Q26_456 | 1 if abnormal kidney function (BUN/creatinine) reported | binary, proxy | 198 (5.4%) | 87 (4.7%) | 111 (6.1%) | −0.06 | 0.00 |
| Laboratory and diagnostics | Abnormal urinalysis or urine culture | Q26_459 | abnormal urinalysis / urine culture | binary | 128 (3.5%) | 78 (4.2%) | 50 (2.7%) | 0.08 | 0.00 |
| Medications and treatments | As-needed medication given | Q48_39 | 1 if PRN medications were given | binary, proxy | 340 (9.3%) | 180 (9.7%) | 160 (8.8%) | 0.03 | 0.00 |
| Medications and treatments | As-needed respiratory medication given | Q48_47, Q48_56 | 1 if nebulizer or bronchodilator given | binary, proxy | 278 (7.6%) | 145 (7.8%) | 133 (7.3%) | 0.02 | 0.00 |
| Medications and treatments | IV or IM antibiotic given | Q48_40 | 1 if an IV/IM antibiotic was given | binary, proxy | 57 (1.6%) | 27 (1.5%) | 30 (1.6%) | −0.02 | 0.00 |
| Medications and treatments | Medication adjusted | Q48_38 | 1 if medication adjusted (increase/decrease/stop) | binary, proxy | 288 (7.8%) | 131 (7.1%) | 157 (8.6%) | −0.06 | 0.00 |
| Medications and treatments | IV or IM antibiotic or new IV fluids | Q48_40, Q48_43 | IV/IM antibiotic or new IV fluid | binary | 101 (2.7%) | 50 (2.7%) | 51 (2.8%) | −0.01 | 0.00 |
| Medications and treatments | IV or IM diuretic given | Q48_41 | 1 if IV/IM diuretic given (loop-diuretic dose change not collected) | binary, proxy | 5 (0.1%) | 2 (0.1%) | 3 (0.2%) | −0.02 | 0.00 |
| Advance care planning | Do not resuscitate | Q50 | 1 DNR, 0 full code/other | binary | 1590 (43.3%) | 819 (44.2%) | 771 (42.3%) | 0.04 | 0.00 |
| Advance care planning | Advance directive in place and documented | Q51, Q52_2 | directive 'already in place and documented' | binary, proxy | 1929 (52.5%) | 945 (51.1%) | 984 (54.0%) | −0.06 | 0.00 |
| Advance care planning | Advance directive modified or created for this | Q52_1, Q52_3 | directive modified or newly created for this change in condition | binary | 73 (2.0%) | 42 (2.3%) | 31 (1.7%) | 0.04 | 0.00 |

| Domain | Feature | Survey items | Definition | Type | All | Potentially avoidable | Not avoidable | SMD | Missing, % |
|---|---|---|---|---|---|---|---|---|---|
| | change | | | | | | | | |
| Decision support and evaluation | INTERACT tool used | Q43_151..153 | Stop and Watch, SBAR or Care Path used | binary | 1823 (49.6%) | 925 (50.0%) | 898 (49.3%) | 0.01 | 0.00 |
| Decision support and evaluation | Highest provider evaluation: none or staff only | Q44_189..196 | highest acuity: 0 none/staff only, 1 phone only, 2 secure text, 3 NP/PA/APRN visit, 4 physician/psychiatrist visit | binary | 588 (16.0%) | 234 (12.6%) | 354 (19.4%) | −0.19 | 0.00 |
| Decision support and evaluation | Highest provider evaluation: telephone | Q44_189..196 | highest acuity: 0 none/staff only, 1 phone only, 2 secure text, 3 NP/PA/APRN visit, 4 physician/psychiatrist visit | binary | 2065 (56.2%) | 1178 (63.6%) | 887 (48.7%) | 0.30 | 0.00 |
| Decision support and evaluation | Highest provider evaluation: secure text | Q44_189..196 | highest acuity: 0 none/staff only, 1 phone only, 2 secure text, 3 NP/PA/APRN visit, 4 physician/psychiatrist visit | binary | 154 (4.2%) | 71 (3.8%) | 83 (4.6%) | −0.04 | 0.00 |
| Decision support and evaluation | Highest provider evaluation: NP, PA, or APRN visit | Q44_189..196 | highest acuity: 0 none/staff only, 1 phone only, 2 secure text, 3 NP/PA/APRN visit, 4 physician/psychiatrist visit | binary | 585 (15.9%) | 267 (14.4%) | 318 (17.5%) | −0.08 | 0.00 |
| Decision support and evaluation | Highest provider evaluation: physician visit | Q44_189..196 | highest acuity: 0 none/staff only, 1 phone only, 2 secure text, 3 NP/PA/APRN visit, 4 physician/psychiatrist visit | binary | 281 (7.7%) | 101 (5.5%) | 180 (9.9%) | −0.17 | 0.00 |
| Decision support and evaluation | APRN examined or consulted | Q35, Q38 | APRN examined or consulted | binary | 1248 (34.0%) | 535 (28.9%) | 713 (39.1%) | −0.22 | 0.00 |
| Decision support and evaluation | SBAR used | Q43_152 | 1 if SBAR was used (count not collected) | binary, proxy | 1714 (46.7%) | 876 (47.3%) | 838 (46.0%) | 0.03 | 0.00 |
| 4M checklist items | Altered mental status | Q24_3 | altered mental status (new/worsening) | binary | 923 (25.1%) | 494 (26.7%) | 429 (23.5%) | 0.07 | 0.00 |
| 4M checklist items | Behavioral symptoms | Q24_4 | behavioural symptoms (agitation, psychosis) | binary | 203 (5.5%) | 84 (4.5%) | 119 (6.5%) | −0.09 | 0.00 |
| 4M checklist items | Unresponsive | Q24_28 | unresponsive | binary | 175 (4.8%) | 81 (4.4%) | 94 (5.2%) | −0.04 | 0.00 |
| 4M checklist items | Presumed delirium | Q29_557 | presumed diagnosis: delirium | binary | 44 (1.2%) | 24 (1.3%) | 20 (1.1%) | 0.02 | 0.00 |
| 4M checklist items | Presumed behavioral change or psychosis | Q29_552, Q29_564 | presumed diagnosis: behavioural change or psychosis | binary | 191 (5.2%) | 82 (4.4%) | 109 (6.0%) | −0.07 | 0.00 |
| 4M checklist items | Anxiety or depression at admission | Q12_1, Q12_9, Q15_2 | anxiety or depression at admission | binary | 1855 (50.5%) | 935 (50.5%) | 920 (50.5%) | 0.00 | 0.00 |
| 4M checklist items | Bipolar disorder or schizophrenia | Q12_2, Q12_21 | bipolar or schizophrenia | binary | 440 (12.0%) | 221 (11.9%) | 219 (12.0%) | −0.00 | 0.00 |
| 4M checklist items | Falls as admission diagnosis | Q12_12 | falls as an admission diagnosis | binary | 405 (11.0%) | 228 (12.3%) | 177 (9.7%) | 0.08 | 0.00 |

| Domain | Feature | Survey items | Definition | Type | All | Potentially avoidable | Not avoidable | SMD | Missing, % |
|---|---|---|---|---|---|---|---|---|---|
| 4M checklist items | Fracture | Q12_13, Q15_10, Q15_11 | fracture (admission / risk) | binary | 248 (6.8%) | 141 (7.6%) | 107 (5.9%) | 0.07 | 0.00 |
| 4M checklist items | Paralysis or paraplegia | Q12_19, Q12_20 | paralysis or paraplegia | binary | 214 (5.8%) | 90 (4.9%) | 124 (6.8%) | −0.08 | 0.00 |
| 4M checklist items | Trauma | Q24_27 | trauma (fall-related or other) | binary | 105 (2.9%) | 82 (4.4%) | 23 (1.3%) | 0.19 | 0.00 |
| 4M checklist items | Medication review done | Q48_51 | medication review done | binary | 491 (13.4%) | 225 (12.2%) | 266 (14.6%) | −0.07 | 0.00 |
| 4M checklist items | New oral medication | Q48_37 | new P.O. medication | binary | 368 (10.0%) | 165 (8.9%) | 203 (11.1%) | −0.07 | 0.00 |
| 4M checklist items | IV or oral steroid | Q48_52, Q48_53 | IV or PO steroid | binary | 22 (0.6%) | 5 (0.3%) | 17 (0.9%) | −0.09 | 0.00 |
| 4M checklist items | High INR | Q26_455 | abnormal lab: INR high | binary | 15 (0.4%) | 5 (0.3%) | 10 (0.5%) | −0.04 | 0.00 |
| 4M checklist items | High blood sugar | Q26_449 | abnormal lab: blood sugar high | binary | 89 (2.4%) | 54 (2.9%) | 35 (1.9%) | 0.06 | 0.00 |
| 4M checklist items | Advance care planning considered | Q51 | advance care planning / directives considered (Yes=1) | binary | 2114 (57.6%) | 1027 (55.5%) | 1087 (59.7%) | −0.08 | 0.00 |

*Note.* Binary rows show n (%); continuous, ordinal and count rows show median [IQR]. Values are per transfer before imputation. Proxy = an approximate measure built from the survey where the intended electronic health record measure was not collected (for example, a reported fall rather than a fall count). Categorical items appear as one row per level. SMD = standardized mean difference, potentially avoidable minus not avoidable. Item numbers refer to the electronic survey form used for these records.

### Supplementary Table S3

*Free-Text Items Used as Narrative Notes*

| Item | Survey section | Prompt on the form | Completed, n (%) |
| --- | --- | --- | --- |
| Q8 (other) | 1. Risk factors | Primary goal of admission: other (describe) | 9 (0.2) |
| Q10 | 1. Risk factors | Please describe other major diagnoses at admission | 2,863 (77.9) |
| Q14 | 1. Risk factors | Please describe other major diagnosis at admission | 103 (2.8) |
| Q18 | 1. Risk factors | Please list dates and reasons for hospitalization in the 30 days before their most recent admission to the facility | 799 (21.8) |
| Q20 | 1. Risk factors | Please list dates and reasons for hospitalization or emergency department visits in the past 12 months | 1,780 (48.5) |
| Q25 | 2. Acute change in condition | Describe other new or worsening symptoms | 767 (20.9) |
| Q27 | 2. Acute change in condition | Please describe other abnormal labs or tests results | 0 (0.0) |
| Q28 | 2. Acute change in condition | Briefly describe the change that led the transfer | 3,498 (95.2) |
| Q30 | 2. Acute change in condition | Please describe other diagnosis or presumed diagnosis | 0 (0.0) |
| Q33 | 3. Actions before transfer | Briefly describe how the changes in Section 2 were evaluated and managed | 3,280 (89.3) |
| Q45 | 3. Actions before transfer | Please describe other medical evaluations/communications done prior to transfer | 0 (0.0) |
| Q47 (other) | 3. Actions before transfer | Testing done prior to transfer: other (describe) | 221 (6.0) |
| Q48 (other) | 3. Actions before transfer | Interventions done prior to transfer: other (describe) | 282 (7.7) |
| Q50 (other) | 3. Actions before transfer | CPR status of resident: other (describe) | 179 (4.9) |

*Note.* Excluded free-text items: the reasons the APRN did not examine the resident (Q37) or the registered nurse was not consulted (Q42), and the advance directive orders added or modified because of the change (Q53), which describe the transfer process after the fact; and the location of chronic pain (Q11, Q13), which was rarely completed. All Section 4 and 5 items were excluded.

#### Supplementary Table S4

*Participating Nursing Homes (De-identified)*

| Facility | Transfers | Residents | Potentially avoidable, % | Age, median | Dementia, % | DNR, % | APRN examined or consulted, % | Telephone-only evaluation, % | Messages within 7 days, % |
|---|---|---|---|---|---|---|---|---|---|
| A | 517 | 241 | 62.5 | 81 | 38.8 | 51.3 | 34.2 | 63.2 | 4.8 |
| B | 443 | 131 | 55.1 | 70 | 19.3 | 6.3 | 31.4 | 57.8 | 6.3 |
| C | 412 | 176 | 53.4 | 69 | 33.2 | 1.9 | 44.2 | 60.9 | 0.2 |
| D | 370 | 136 | 47.0 | 67 | 37.8 | 51.9 | 27.0 | 37.6 | 11.6 |
| E | 244 | 124 | 53.3 | 76 | 25.8 | 44.7 | 37.3 | 56.1 | 0.8 |
| F | 226 | 129 | 54.4 | 84 | 58.1 | 41.6 | 31.9 | 23.5 | 1.8 |
| G | 210 | 111 | 27.6 | 67 | 27.1 | 44.8 | 71.4 | 24.3 | 50.5 |
| H | 182 | 87 | 41.8 | 78 | 30.3 | 48.9 | 23.6 | 67.0 | 0.0 |
| I | 182 | 81 | 66.5 | 82 | 48.3 | 51.6 | 21.4 | 69.8 | 1.6 |
| J | 172 | 107 | 41.9 | 86 | 60.0 | 79.1 | 37.2 | 66.9 | 2.3 |
| K | 162 | 91 | 39.5 | 83 | 40.9 | 65.4 | 23.5 | 75.9 | 0.6 |
| L | 150 | 64 | 46.7 | 73.5 | 38.1 | 56.0 | 30.7 | 52.0 | 0.7 |
| M | 149 | 94 | 47.7 | 85 | 58.0 | 49.7 | 14.1 | 81.9 | 0.0 |
| N | 127 | 72 | 46.5 | 82 | 23.5 | 89.8 | 33.1 | 63.8 | 0.0 |
| O | 72 | 43 | 13.9 | 62.5 | 26.4 | 69.4 | 41.7 | 61.1 | 4.2 |
| P | 54 | 41 | 66.7 | 88 | 51.1 | 96.3 | 25.9 | 72.2 | 0.0 |
| No facility code | 1 | 1 | 0.0 | 66 | — | 100.0 | 0.0 | 0.0 | 0.0 |
| All | 3,673 | 1,721 | 50.4 | 76 | 36.9 | 43.3 | 34.0 | 56.2 | 6.0 |

*Note.* Facilities are labeled A to P in descending order of transfers contributed. Percentages are per transfer; dementia is among transfers with a recorded dementia stage. Residents may appear in more than one facility, so the facility rows sum to more than the total. Messages are linked care-team messages in the 7 days before the transfer day. Every facility contributed transfers from October 2016 through August (I, M) or September 2020, and at least one narrative note was present for 99.6% to 100% of each facility's transfers. DNR = do not resuscitate; APRN = advanced practice registered nurse.

### Supplementary Table S5

*Missing Data in the Structured Predictors: Mechanism and Sensitivity*

#### A. Columns with at least 20 missing values

| Predictor | Missing, % | Missing when avoidable, % | Missing when not avoidable, % | AUROC predicting missingness from other items | p, outcome after other items | Reading |
| --- | --- | --- | --- | --- | --- | --- |
| Glucose, maximum | 93.1 | 92.9 | 93.4 | 0.79 | .98 | Explained by facility and other items |
| Oxygen flow at transfer | 80.0 | 80.1 | 80.0 | 0.78 | .55 | Explained by facility and other items |
| Oxygen saturation, minimum | 47.1 | 44.5 | 49.8 | 0.77 | .09 | Differs by outcome; explained by other items |
| Respiratory rate, maximum | 38.7 | 35.1 | 42.3 | 0.78 | .17 | Differs by outcome; explained by other items |
| Temperature, maximum | 37.8 | 33.8 | 41.8 | 0.78 | .08 | Differs by outcome; explained by other items |
| Shock index, maximum | 37.5 | 34.1 | 40.9 | 0.75 | .35 | Differs by outcome; explained by other items |
| Systolic blood pressure, minimum | 35.8 | 32.3 | 39.4 | 0.76 | .19 | Differs by outcome; explained by other items |
| Heart rate, maximum | 35.1 | 31.6 | 38.6 | 0.78 | .18 | Differs by outcome; explained by other items |
| Dementia stage | 8.4 | 9.3 | 7.5 | 0.70 | .54 | Differs by outcome; explained by other items |
| Days since admission | 1.3 | 1.3 | 1.2 | 0.61 | .76 | Explained by facility and other items |

#### B. Handling of missing values (structured ridge logistic model)

| Strategy | AUROC | Difference from main handling |
| --- | --- | --- |
| Main analysis: median, mode, or clinical reference value plus missing-value flags | 0.650 | Reference |
| Same, without missing-value flags | 0.649 | −0.000 |
| Predictors missing for more than 20% of transfers dropped | 0.649 | −0.001 |
| Regression-based imputation, without flags | 0.648 | −0.002 |
| Imputed values shifted by −1 to +1 SD (delta-adjusted, without flags) | 0.647 to 0.652 | −0.002 to +0.003 (vs 0.649 without flags) |

*Note.* Little's test of MCAR on the 10 continuous and ordinal columns with missing values: $\chi^2 = 710.8$, $df = 256$, $p < .001$. Every column's missingness also depended on facility ($p < .05$). "Differs by outcome" means the missing share differed between avoidable and unavoidable transfers (Fisher test); in every such column, the outcome added no information once the other items were in the model ($p \geq .08$), which is compatible with data missing at random. Panel B uses a model without random effects and resident-grouped 5-fold cross-validation, so its AUROCs are not comparable with Table 2. Three further columns had fewer than 20 missing values (age, prior hospital transfer, and prior emergency or hospital visits; 0.1% to 0.2%). AUROC = area under the receiver operating characteristic curve; MCAR = missing completely at random; SD = standard deviation.

### Supplementary Table S6

*Paired Comparisons of Discrimination in the Primary Validation Scheme*

| Comparison | AUROC | Reference | Difference (95% CI) | p |
| --- | --- | --- | --- | --- |
| *Narrative text* | | | | |
| Embeddings and 4M counts, regression | 0.649 | Structured, regression | 0.024 (0.003 to 0.044) | .024 |
| Embeddings and 4M counts, boosted trees | 0.647 | Structured, regression | 0.022 (−0.002 to 0.044) | .06 |
| Lexical and embedding views, regression | 0.660 | Structured, regression | 0.035 (0.008 to 0.060) | .010 |
| Lexical and embedding views, regression | 0.660 | Embeddings and 4M counts | 0.011 (−0.008 to 0.031) | .26 |
| Transformer | 0.627 | Structured, regression | 0.002 (−0.026 to 0.036) | .87 |
| Transformer | 0.627 | Lexical and embedding views | −0.033 (−0.063 to 0.003) | .07 |
| *Controls* | | | | |
| Lexical and embedding views, text shuffled within facility | 0.612 | Structured, regression | −0.013 (−0.027 to 0.005) | .12 |
| Lexical and embedding views, real text | 0.660 | Same model, shuffled text | 0.048 (0.013 to 0.080) | .010 |
| Lexical and embedding views, unmasked notes | 0.660 | Same model, masked notes | −0.000 (−0.004 to 0.005) | .98 |
| Embeddings and 4M counts, text shuffled within facility | 0.608 | Structured, regression | −0.017 (−0.037 to 0.000) | .056 |
| Embeddings and 4M counts, real text | 0.649 | Same model, shuffled text | 0.041 (0.011 to 0.068) | .004 |
| Embeddings and 4M counts, unmasked notes | 0.649 | Same model, masked notes | 0.000 (−0.002 to 0.003) | .84 |
| Embeddings and 4M counts, 14-day message window | 0.647 | Same model, 7-day window | −0.002 (−0.008 to 0.002) | .37 |
| Embeddings and 4M counts, 30-day message window | 0.647 | Same model, 7-day window | −0.002 (−0.006 to 0.003) | .44 |
| Embeddings and 4M counts, 60-day message window | 0.649 | Same model, 7-day window | −0.001 (−0.007 to 0.006) | .92 |
| *4M information added to structured predictors* | | | | |
| NER mention counts | 0.630 | Structured, regression | 0.006 (−0.009 to 0.020) | .47 |
| 34 clinical signals, similarity to whole narrative | 0.645 | Structured, regression | 0.020 (0.002 to 0.037) | .024 |
| Taxonomy anchors, similarity to whole narrative | 0.637 | Structured, regression | 0.012 (−0.007 to 0.032) | .20 |
| 34 clinical signals, similarity to 4M sentences | 0.639 | Structured, regression | 0.015 (−0.005 to 0.033) | .15 |
| 34 clinical signals, counts of 4M sentences | 0.625 | Structured, regression | −0.000 (−0.023 to 0.019) | .97 |
| Taxonomy anchors, similarity to 4M sentences | 0.636 | Structured, regression | 0.011 (−0.007 to 0.028) | .23 |
| Taxonomy anchors, counts of 4M sentences | 0.627 | Structured, regression | 0.002 (−0.017 to 0.021) | .80 |
| 34 clinical signals, similarity to 4M mention spans | 0.634 | Structured, regression | 0.009 (−0.004 to 0.023) | .26 |
| 34 clinical signals, 4M sentences pooled by M | 0.637 | Structured, regression | 0.012 (−0.001 to 0.026) | .074 |
| 34 clinical signals, sentences without a 4M mention | 0.638 | Structured, regression | 0.013 (0.001 to 0.026) | .044 |
| *4M representation, framing, and content: direct comparisons* | | | | |
| 34 clinical signals, whole narrative | 0.645 | NER mention counts | 0.014 (−0.003 to 0.032) | .096 |
| Taxonomy anchors, similarity to 4M sentences | 0.636 | Same anchors, counts | 0.009 (−0.011 to 0.028) | .38 |
| 34 clinical signals, similarity to 4M sentences | 0.639 | Same signals, counts | 0.015 (−0.003 to 0.035) | .13 |
| 34 clinical signals, counts of 4M sentences | 0.625 | Taxonomy anchors, counts | −0.002 (−0.023 to 0.017) | .83 |
| 34 clinical signals, similarity to 4M | 0.639 | Taxonomy anchors, similarity | 0.003 (−0.006 to 0.016) | .53 |

| Comparison | AUROC | Reference | Difference (95% CI) | p |
| --- | --- | --- | --- | --- |
| sentences | | | | |
| 34 clinical signals, whole narrative | 0.645 | Taxonomy anchors, whole narrative | 0.008 (−0.001 to 0.016) | .080 |
| 34 clinical signals, similarity to 4M mention spans | 0.634 | NER mention counts (same spans) | 0.003 (−0.012 to 0.018) | .70 |
| 34 clinical signals, 4M sentences | 0.639 | Same signals, 4M mention spans | 0.006 (−0.011 to 0.021) | .43 |
| 34 clinical signals, 4M sentences pooled by M | 0.637 | Same signals, 4M sentences pooled | −0.002 (−0.013 to 0.009) | .71 |
| 34 clinical signals, 4M sentences | 0.639 | Same signals, sentences without 4M | 0.001 (−0.020 to 0.024) | .93 |
| 34 clinical signals, 4M sentences | 0.639 | Same signals, whole narrative | −0.005 (−0.016 to 0.003) | .24 |
| *4M information added to text models* | | | | |
| Lexical and embedding views + NER counts | 0.660 | Lexical and embedding views | 0.000 (−0.007 to 0.007) | .91 |
| Lexical and embedding views + 34 clinical signals | 0.661 | Lexical and embedding views | 0.001 (−0.005 to 0.006) | .81 |
| Embeddings without NER counts | 0.648 | Embeddings and 4M counts | −0.001 (−0.010 to 0.007) | .79 |

*Note.* All models are penalized logistic regression with facility and resident random intercepts unless stated. Differences and 95% confidence intervals come from a two-stage cluster bootstrap (1,000 replicates); p values are nominal. $n = 3,616$ transfers (3,622 for the single-repeat message-window comparisons).

#### Supplementary Table S7

*Transformer Variants Compared With the Full Transformer, Primary Validation Scheme*

| Variant | AUROC | Repeats | Difference from full transformer (95% CI) | p |
|---|---|---|---|---|
| Corrected taxonomy | 0.624 | 3 | −0.003 (−0.022 to 0.019) | .88 |
| No random effects | 0.636 | 3 | 0.009 (−0.002 to 0.021) | .14 |
| Residual on the regression score | 0.582 | 3 | −0.045 (−0.089 to 0.011) | .16 |
| Random taxonomy tree of the same size | 0.617 | 1 | 0.018 (−0.005 to 0.033) | .13 |
| No taxonomy attention bias | 0.605 | 1 | 0.006 (−0.008 to 0.023) | .42 |
| No domain-restricted heads | 0.609 | 1 | 0.009 (−0.004 to 0.020) | .16 |
| Sentence embedding added to concept tokens | 0.606 | 1 | 0.007 (−0.017 to 0.032) | .60 |
| Sentence embedding in place of concept embedding | 0.617 | 1 | 0.018 (−0.009 to 0.046) | .23 |
| No concept tokens | 0.470 | 1 | −0.129 (−0.167 to −0.081) | .001 |
| Structured fields only | 0.481 | 1 | −0.119 (−0.156 to −0.066) | .001 |
| No message tokens | 0.617 | 1 | 0.018 (−0.012 to 0.042) | .29 |
| Unmasked notes | 0.626 | 1 | 0.027 (−0.006 to 0.054) | .12 |
| Text shuffled within facility | 0.455 | 1 | −0.144 (−0.185 to −0.104) | .001 |
| Smaller model (64 dimensions, 2 layers) | 0.592 | 1 | −0.007 (−0.046 to 0.033) | .74 |
| One token per one-hot column | 0.584 | 1 | −0.016 (−0.039 to 0.007) | .18 |
| Clinical ModernBERT encoder | 0.609 | 1 | 0.009 (−0.012 to 0.029) | .42 |
| BioClinicalBERT 4M encoder | 0.623 | 1 | 0.024 (−0.009 to 0.047) | .20 |
| 14-day message window | 0.600 | 1 | 0.001 (−0.011 to 0.013) | .93 |
| 30-day message window | 0.604 | 1 | 0.005 (−0.015 to 0.023) | .58 |
| 60-day message window | 0.626 | 1 | 0.027 (−0.004 to 0.061) | .14 |

*Note.* Each variant is compared with the full transformer on the same transfers and repeats; single-repeat variants are compared with the first repeat of the full transformer (AUROC 0.599 in that repeat), so their AUROCs are not directly comparable with the three-repeat AUROC of 0.627. p values are nominal.

### Supplementary Table S8

*Incremental Value of Care-Team Messages Over the Structured and Note Predictors*

#### A. Joint test of the 11 message features

| Message window | Transfers | Potentially avoidable | Residents | Wald $\chi^2$ (11 df) | p | Outcome events per parameter |
|---|---|---|---|---|---|---|
| 7 days | 221 | 80 | 160 | 15.4 | .16 | 6.2 |
| 14 days | 290 | 108 | 198 | 20.0 | .045 | 8.3 |
| 30 days | 384 | 147 | 240 | 17.8 | .086 | 11.3 |
| 60 days | 487 | 187 | 281 | 17.5 | .094 | 14.4 |

#### B. Selected message features, odds ratio per SD (95% CI)

| Feature | 7 days | 14 days | 30 days | 60 days |
|---|---|---|---|---|
| Resident or family insisted on transfer | 0.35 (0.13–0.92) | 0.37 (0.15–0.91) | 0.45 (0.22–0.93) | 0.62 (0.35–1.10) |
| Clinician insisted on transfer | 1.34 (0.61–2.96) | 1.27 (0.66–2.41) | 1.69 (1.01–2.84) | 1.33 (0.85–2.07) |
| Staff concern | 1.47 (0.90–2.38) | 1.27 (0.86–1.86) | 1.21 (0.84–1.75) | 1.19 (0.87–1.63) |
| Limits of on-site capability | 1.35 (0.80–2.29) | 1.41 (0.92–2.15) | 1.29 (0.86–1.92) | 1.19 (0.86–1.66) |
| What Matters mentions | 0.86 (0.63–1.19) | 0.87 (0.63–1.21) | 0.72 (0.54–0.94) | 0.78 (0.60–0.99) |
| Medication mentions | 1.05 (0.74–1.47) | 1.09 (0.81–1.47) | 1.03 (0.80–1.33) | 1.06 (0.82–1.38) |
| Mentation mentions | 0.74 (0.51–1.09) | 0.59 (0.38–0.93) | 0.74 (0.54–1.01) | 0.70 (0.51–0.95) |
| Mobility mentions | 1.18 (0.91–1.53) | 1.17 (0.90–1.52) | 0.99 (0.78–1.27) | 0.95 (0.73–1.25) |

*Note.* Among transfers with linked messages in each window, a logistic model with a cross-fitted risk score from the structured and note predictors was compared with a model adding 11 message features (affirmed 4M mention counts for each M and similarity to 7 care process concepts). Standard errors are clustered by resident; p values are nominal. Cohorts of wider windows contain the narrower ones. The three process concepts not shown (provider unavailable, delayed recognition, recent admission) had confidence intervals including 1 in every window.

**Supplementary Figure S1.** Discrimination of the prediction models in four validation schemes. Points show the AUROC and lines its 95% confidence interval from a two-stage cluster bootstrap; the dashed line marks the structured-only regression model. (A) Primary scheme, in which neither the residents nor the facilities in a test fold were seen in training. (B) Whole facilities held out. (C) Residents held out within facilities seen in training. (D) Training on the earlier 70% of transfers and testing on the latest 30%.

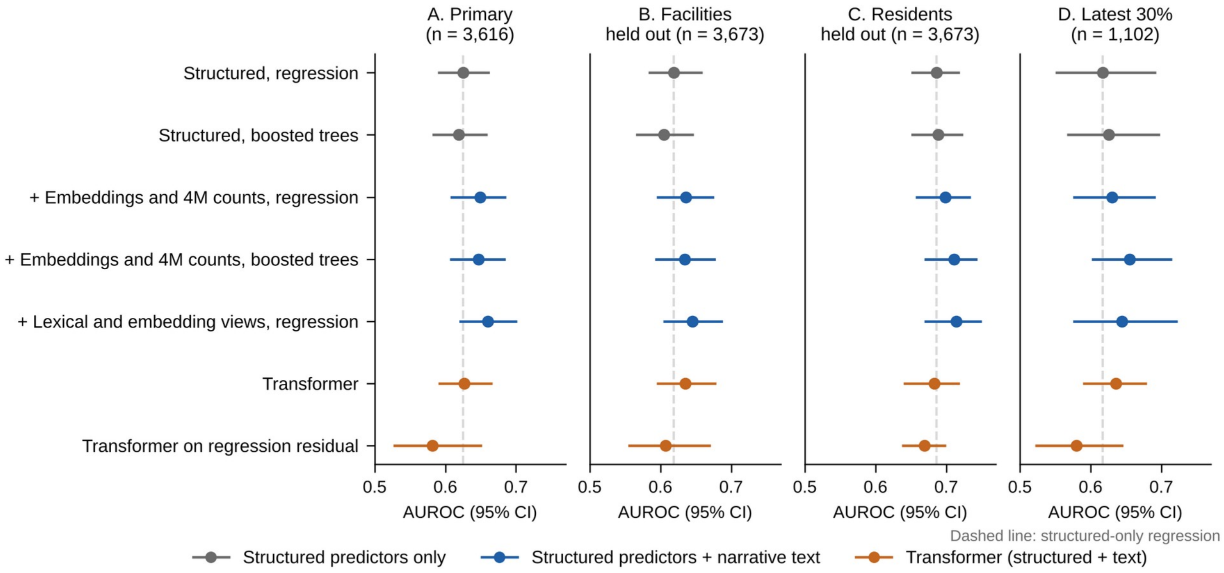

**Supplementary Figure S2.** Decision curves in the primary validation scheme. Net benefit of flagging transfers whose predicted probability of being potentially avoidable exceeds each threshold, compared with flagging every transfer and flagging none.

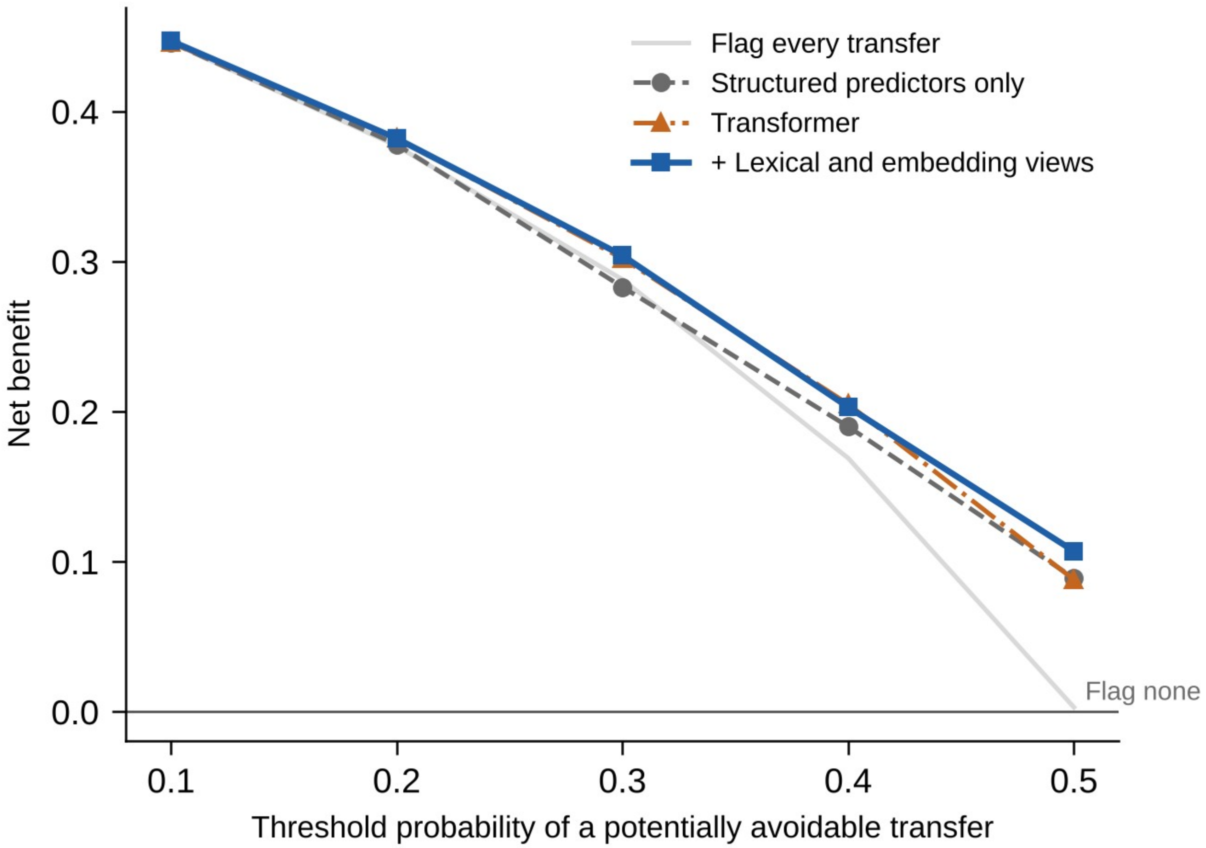

**Supplementary Figure S3.** Learning curves in the primary validation scheme. AUROC when each model is trained on 25%, 50%, 75%, and 100% of each training fold; single repeat.

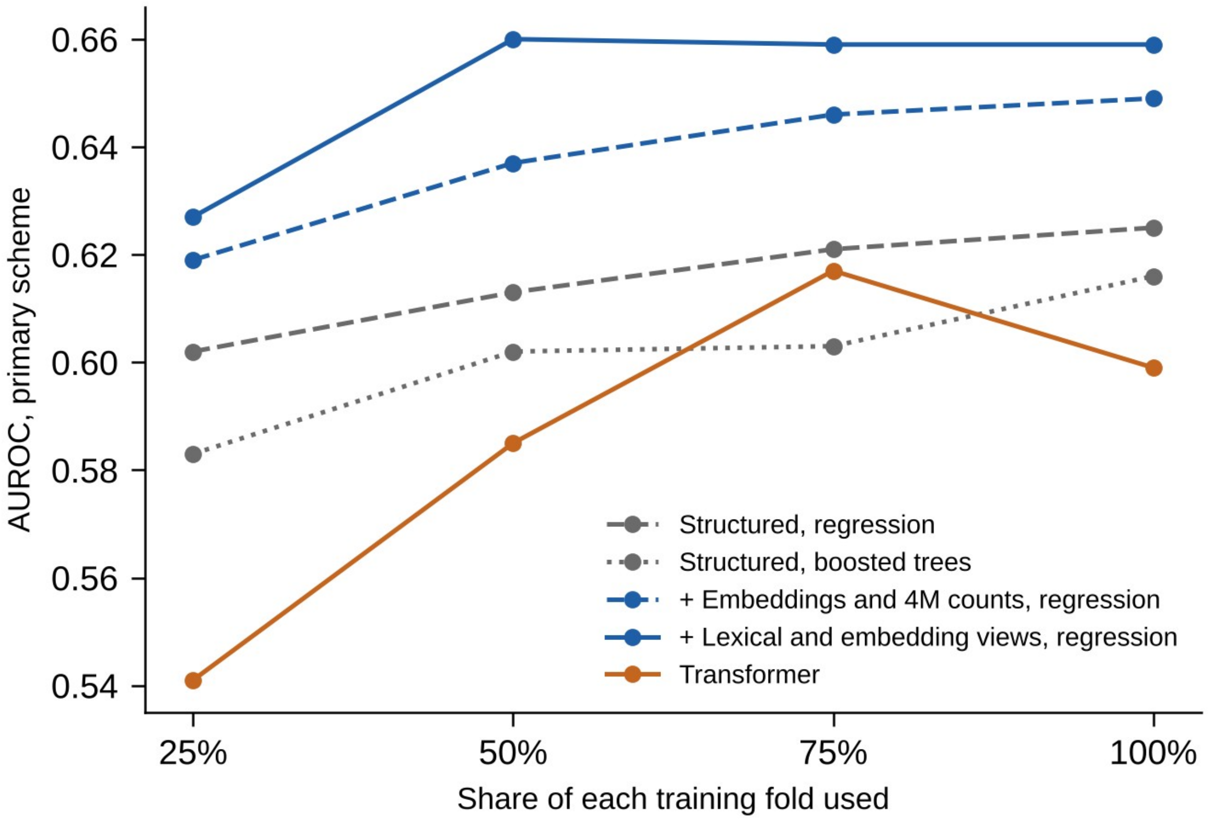

**Supplementary Figure S4.** Framing and representation of 4M information. AUROC (95% CI) in the primary validation scheme for structured predictors plus 34 anchors drawn from the expert 4M taxonomy (grey) or 34 clinically framed 4M signals (blue), entered as counts of 4M sentences assigned to their nearest anchor or as semantic similarity to the 4M sentences or to the whole narrative. Values under each interval are calibration slopes. Reference lines mark structured predictors alone (0.625) and the best text model (0.660).

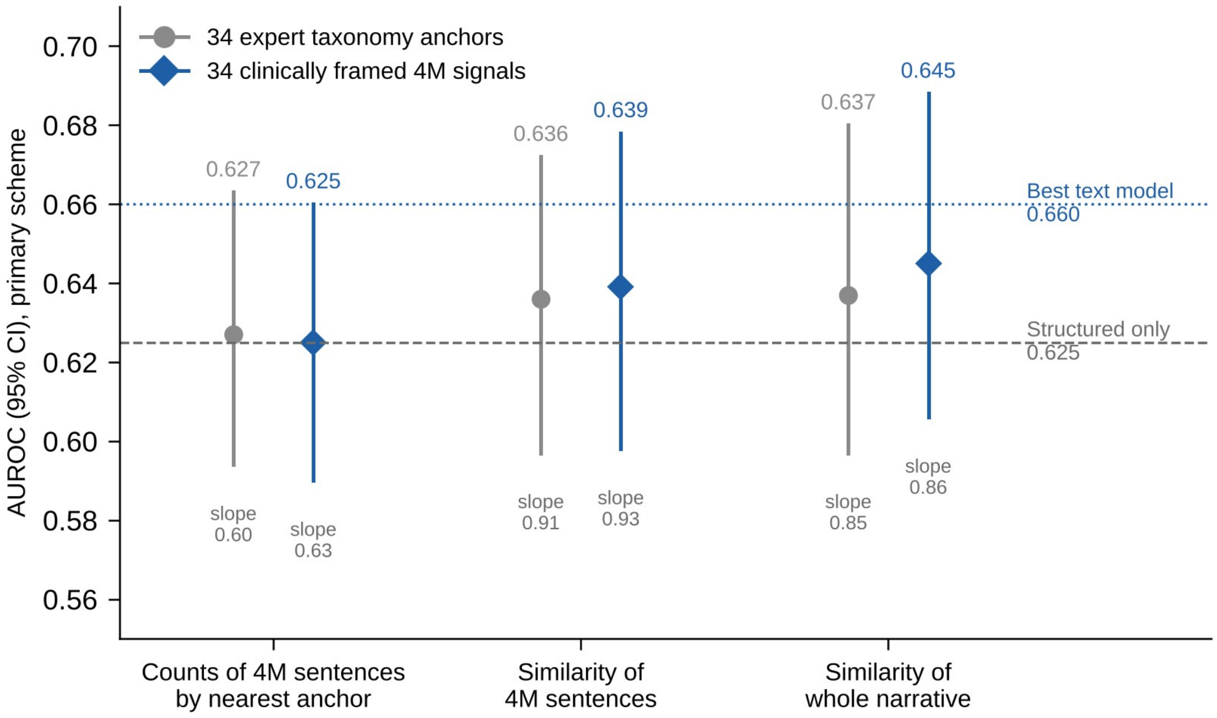
